# Free-living wrist accelerometry detects gait alterations years before Parkinson’s disease diagnosis in a population cohort

**DOI:** 10.64898/2026.12.22.26371246

**Authors:** Li Zhou, Ashley Brill, Sajila Wickramaratne, Giorgio Ricciardiello Mejia, Kang Hyun Ryu, Yuguang Xiong, Salonee Marwaha, Katarina Gunter, Ankit Parekh, Fanny M Elahi, Andreas Brink-Kjaer, Emmanuel H During

**Author notes:** **Corresponding Author:** Emmanuel During, MD Department of Neurology, Icahn School of Medicine at Mount Sinai, NY, USA. Shared last authorship (Andreas Brink-Kjaer, Emmanuel H During).

## Abstract

Parkinson’s disease (PD) develops over years before clinical diagnosis is made, yet scalable approaches for detecting early motor alterations remain limited. Wrist-worn accelerometers offer a low participant-burden method for capturing gait patterns in free-living conditions, but their ability to identify pre-diagnostic PD-related motor features has not been demonstrated at population scale. Here, we validated a walking-bout detection algorithm using two independent datasets (Capture-24, n = 151; WearGait-PD, n = 185) and applied it to wrist accelerometry data from 74,147 UK Biobank subjects (73,687 controls, 132 prevalent PD, 328 incident PD). From detected walking periods, we extracted clinically interpretable gait-related features: arm swing amplitude, cadence, and movement micro-irregularity. Individuals with prevalent PD exhibited trends toward reduced arm swing amplitude, variability, and increased cadence. Prospectively, lower arm swing amplitude and higher cadence were associated with incident PD risk over a mean follow-up of 5.5 years. A survival random forest model incorporating gait-related features achieved a time-dependent AUROC of 0.77 and AUPRC of 0.03 by year 7. These findings suggest that single-wrist accelerometry can detect subtle gait alterations in free-living conditions several years before diagnosis, providing clinically interpretable, walking-derived markers for phenotyping pre-diagnostic motor alterations beyond broader accelerometry-based measures.

## INTRODUCTION

Parkinson’s disease (PD) is the second most common neurodegenerative disease, affecting more than 11 million individuals worldwide,^1^ and has the fastest-growing prevalence among neurodegenerative diseases.^2,3^ PD onset is insidious, and its progression typically spans two decades or more. Clinical diagnosis requires evidence of specific motor features (“parkinsonism”) on examination, defined by bradykinesia (progressive reduction of speed/amplitude with repeated movements), rigidity and/or rest tremor.^4^ To date, no disease-modifying therapy exists for PD.^5^ Such interventions are most likely to be effective if applied during the early, pre-diagnostic phase, however, most individuals remain undiagnosed until overt motor symptoms emerge. Scalable approaches for early PD detection could transform therapeutic development by enabling large-scale prevention trials and facilitating the identification of targetable disease pathways.

Accelerometers embedded in widely used consumer wearables can detect gait-related motor abnormalities associated with PD, including reduced arm swing, loss of movement smoothness, altered walking cadence, higher step time variability and asymmetry, and slower peak angular velocity.^6–10^ Such subtle motor deviations can even be detected years before clinical diagnosis in at-risk individuals, such as carriers of *LRRK2* mutation or people with rapid-eye-movement sleep behavior disorder (RBD).^11,12^ However, most prior studies have relied on lab-based protocols requiring multiple sensors (four limbs and/or lower back) or smartphone applications with specific testing conditions (e.g., timed walking task, dual tasking, or rapid alternating tap testing), or have focused narrowly on tremor rather than a broader set of detectable changes.^7,13,14^ Although such approaches may be useful for patient monitoring, they are difficult to scale and are not suited for passive free-living applications.

A prior UK Biobank (UKBB) study demonstrated that aggregated features derived from wrist-worn free-living accelerometry, including sleep-wake patterns and physical activity during sedentary, light, and moderate-to-vigorous activity, can predict PD and its prodromal stage, suggesting that early motor changes might be detectable in free-living settings.^15^ Nonetheless, these metrics are aggregated, non-walking-specific, and less directly tied to gait-related motor features, limiting their clinical interpretability.^15^ To date, relatively few studies have tested wrist-worn accelerometer-based gait-related motor detection in real-world settings.^16,17^ However, these earlier studies focused on patients already diagnosed with PD with limited sample size (n = 25 and n = 27, respectively).^16,17^ It remains unclear whether a single wrist-worn accelerometer can detect subtle gait-related motor changes before PD diagnosis. To address these gaps, we previously developed a pipeline to detect ambulation periods and automatically compute handcrafted gait-related motor features relevant to PD.^18^ However, both the detection pipeline and the utility of these features require further validation.

Therefore, in this study we aimed to 1) validate a conservative walking-bout detector designed to identify sustained, rhythmic ambulation using wrist accelerometer data in healthy controls and individuals diagnosed with PD; and 2) investigate whether gait-related motor features (arm swing, movement micro-irregularity, and cadence) derived from single wrist accelerometry during stable walking periods are altered in patients with fully manifest PD; and 3) determine whether these gait-related motor features are associated with future disease onset.

## RESULTS

### Validation of walking detection model

There was a total of 151 adult subjects in Capture-24 dataset comprised of 99 females and 52 males. On average, a total of 16.97 hours were annotated per subject. Of a mean total daily walking duration of 36.4 minutes, walking was detected with a sensitivity of 0.590 ± 0.308, a specificity of 0.956 ± 0.195, and a precision of 0.693 ± 0.337, and of a mean daily amount of 72.5 minutes, walking + activity was detected with a sensitivity of 0.091 ± 0.103, a specificity of 0.956 ± 0.195, and a precision of 0.510 ± 0.322. Detailed comparison of performance across age and gender subgroups is displayed in Supplementary Table 1. The detector’s high specificity and lower sensitivity reflect its intended prioritization of sustained, stable walking rather than comprehensive detection of brief walking episodes.

In the WearGait-PD dataset, in-clinic free-walking was detected with a sensitivity of 0.628 ± 0.309, a specificity of 0.894 ± 0.128, and a precision of 0.915 ± 0.091 in the right wrist for PD subjects. Similarly, in control subjects, walking was detected with a sensitivity of 0.765 ± 0.262, a specificity of 0.852 ± 0.125, and a precision of 0.871 ± 0.095 in the right wrist. Walking was detected with similar performance in men and women, as well as when using the left wrist (Supplementary Table 2). A visualization of detected walking using wrist accelerometer data together with camera annotations is displayed in Supplementary Figure 1.

### Associations between accelerometry-derived cadence and walkway-derived cadence

In the controlled self-paced and hurried pace tasks, the wrist-accelerometer derived cadence was compared to that derived from a walkway. The wrist-accelerometer based cadence had a moderate spearman correlation to the gold standard of 0.67 (p < 0.001) for self-pace and 0.52 (p < 0.001) during hurried pace (Supplementary Figure 2). Bland–Altman analysis showed a mean bias of 3.43 steps/min for self-paced walking, with 95% limits of agreement from −27.98 to 34.83 steps/min, and a mean bias of −6.33 steps/min for hurried walking, with limits of agreement from −42.67 to 30.00 steps/min (Supplementary Figure 3). When free-walking cadence was compared with walkway-derived self-paced cadence in the subset with available data (n = 14), the correlation was 0.85 (p < 0.001; Supplementary Figure 4), with a mean bias of −0.38 steps/min and limits of agreement from −11.24 to 10.48 steps/min (Supplementary Figure 3). This comparison should be interpreted as a supportive cross-context evaluation, reflecting performance under longer and more natural walking sequences that better match the intended use of the method, rather than as a strict method-agreement assessment under identical test conditions.

### Associations between gait-related motor features and prevalent PD

Supplementary Table 3 summarizes the demographic characteristics and gait-related motor features of prevalent PD patients and matched control subjects. Compared to control subjects, PD patients showed significantly lower daily walking duration (10.6 ± 11.2 vs. 16.9 ± 14.9 min/day, P_adjusted_ < 0.001) and cadence variability (0.07 ± 0.04 vs. 0.09 ± 0.07, P_adjusted_ = 0.048), as well as marginally lower arm swing amplitude (0.84 ± 0.18 vs. 0.86 ± 0.13, P_adjusted_ = 0.085). Conversely, subjects with PD had a marginally increased mean cadence (108.3 ± 6.2 vs. 106.9 ± 6.2, P_adjusted_ = 0.061). After adjustment for multiple comparisons, only the difference in daily walking duration remained statistically significant (false discovery rate [FDR]-adjusted P = 0.012).

### Associations between gait-related motor features and incident PD

Table 1 shows demographic characteristics and gait-related motor features of the control and incident PD groups. In the control group, the mean age was 61.9 years, 43.3% were male, and the mean follow-up duration was 7.9 years. In the incident PD group, the mean age was 68.9 years, 65.5% were male, and the follow-up duration was on average 5.5 years. Mean durations of walking and jogging bouts lasting ≥30 seconds were similar between incident PD cases and controls at baseline (walking: 17.4 ± 16.7 vs. 16.4 ± 15.1 min/day).

**Table 1.**
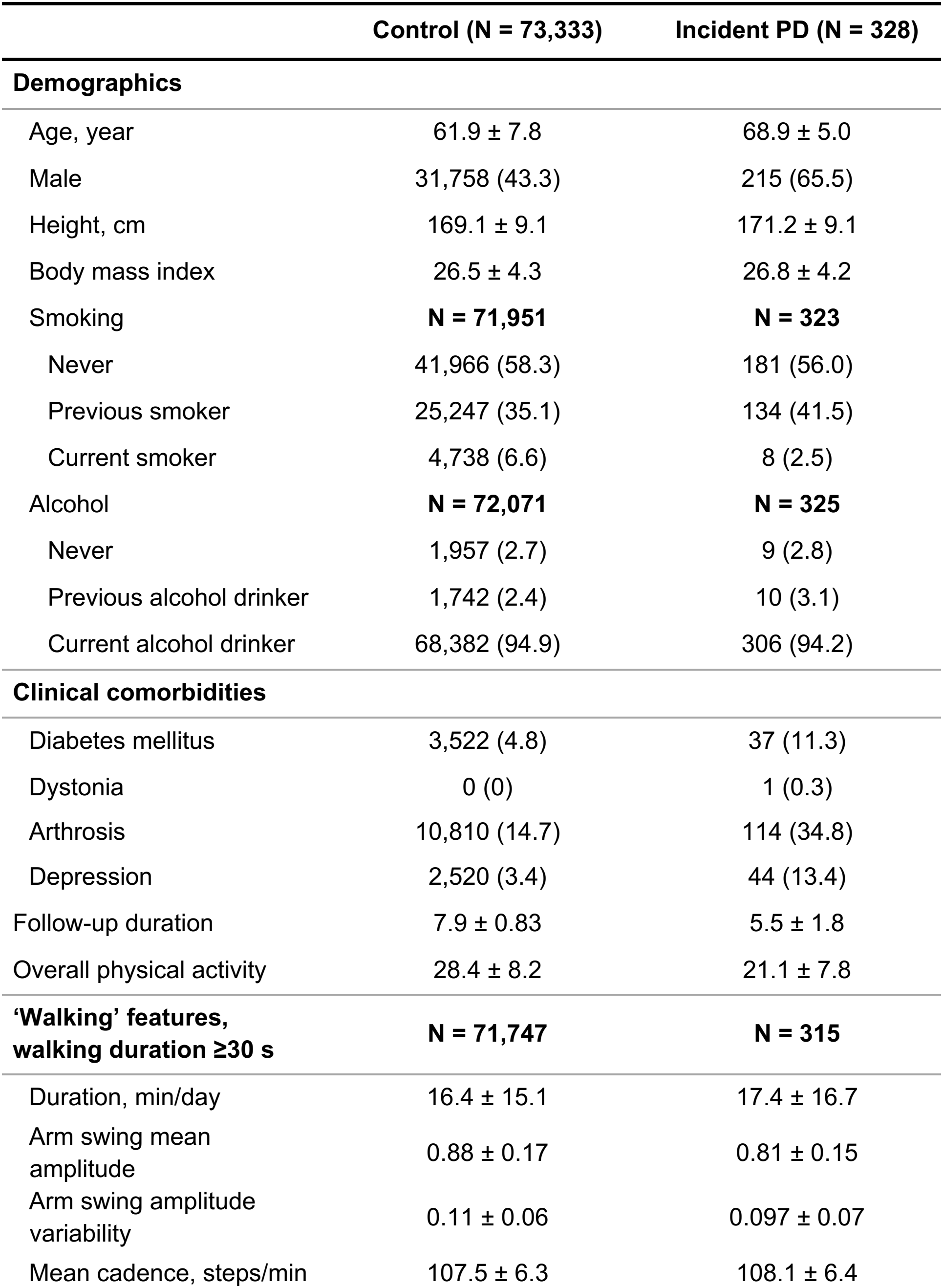
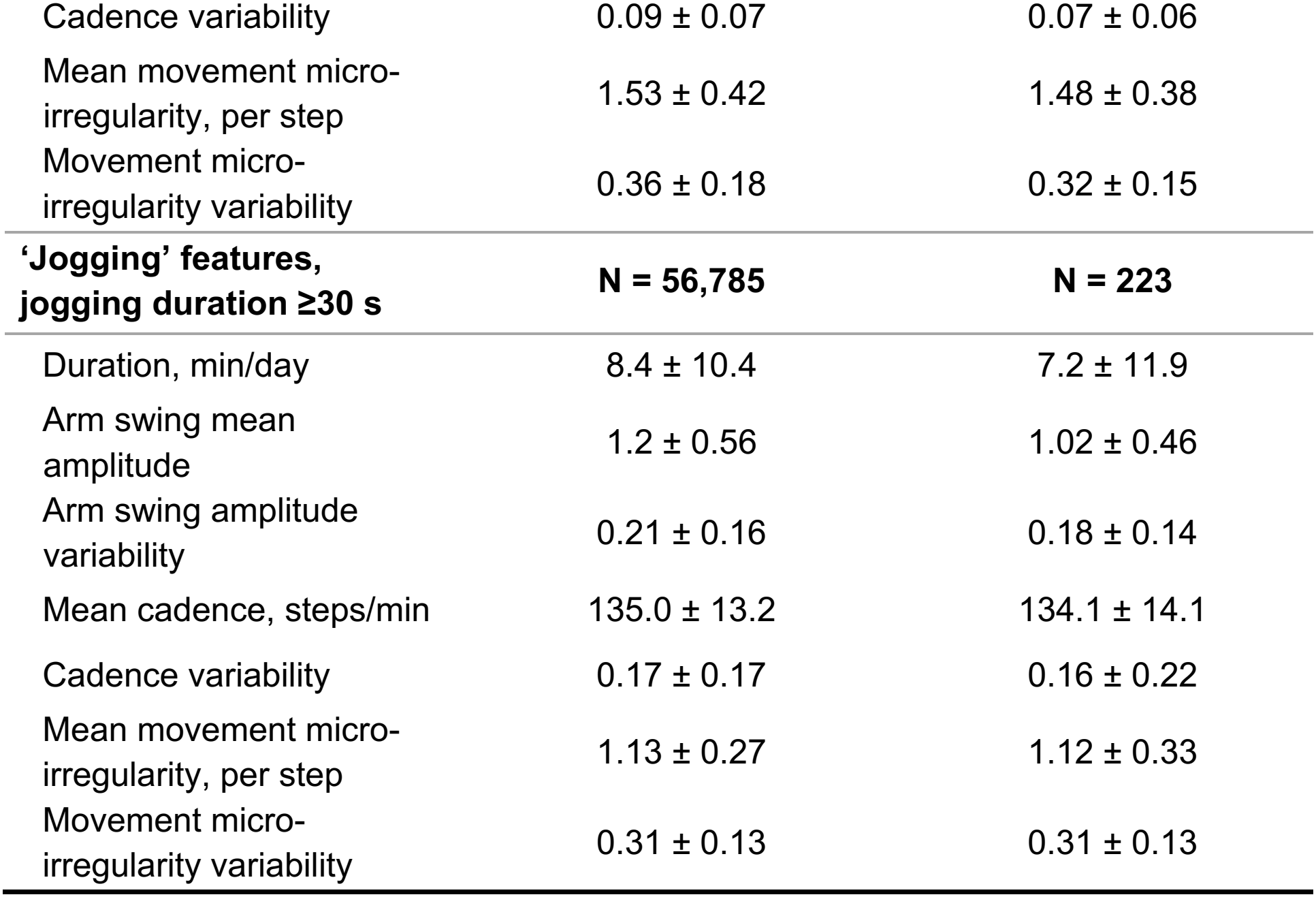
Demographics and gait features among control subjects and incident PD at baseline. PD, Parkinson’s disease.

|  | **Control (N = 73,333)** | **Incident PD (N = 328)** |
|---|---|---|
| **Demographics** |  |  |
| Age, year | 61.9 ± 7.8 | 68.9 ± 5.0 |
| Male | 31,758 (43.3) | 215 (65.5) |
| Height, cm | 169.1 ± 9.1 | 171.2 ± 9.1 |
| Body mass index | 26.5 ± 4.3 | 26.8 ± 4.2 |
| Smoking | **N = 71,951** | **N = 323** |
| Never | 41,966 (58.3) | 181 (56.0) |
| Previous smoker | 25,247 (35.1) | 134 (41.5) |
| Current smoker | 4,738 (6.6) | 8 (2.5) |
| Alcohol | **N = 72,071** | **N = 325** |
| Never | 1,957 (2.7) | 9 (2.8) |
| Previous alcohol drinker | 1,742 (2.4) | 10 (3.1) |
| Current alcohol drinker | 68,382 (94.9) | 306 (94.2) |
| **Clinical comorbidities** |  |  |
| Diabetes mellitus | 3,522 (4.8) | 37 (11.3) |
| Dystonia | 0 (0) | 1 (0.3) |
| Arthrosis | 10,810 (14.7) | 114 (34.8) |
| Depression | 2,520 (3.4) | 44 (13.4) |
| Follow-up duration | 7.9 ± 0.83 | 5.5 ± 1.8 |
| Overall physical activity | 28.4 ± 8.2 | 21.1 ± 7.8 |
| **‘Walking’ features, walking duration ≥30 s** | **N = 71,747** | **N = 315** |
| Duration, min/day | 16.4 ± 15.1 | 17.4 ± 16.7 |
| Arm swing mean amplitude | 0.88 ± 0.17 | 0.81 ± 0.15 |
| Arm swing amplitude variability | 0.11 ± 0.06 | 0.097 ± 0.07 |
| Mean cadence, steps/min | 107.5 ± 6.3 | 108.1 ± 6.4 |
| Cadence variability | 0.09 ± 0.07 | 0.07 ± 0.06 |
| Mean movement micro-irregularity, per step | 1.53 ± 0.42 | 1.48 ± 0.38 |
| Movement micro-irregularity variability | 0.36 ± 0.18 | 0.32 ± 0.15 |
| **‘Jogging’ features, jogging duration ≥30 s** | **N = 56,785** | **N = 223** |
| Duration, min/day | 8.4 ± 10.4 | 7.2 ± 11.9 |
| Arm swing mean amplitude | 1.2 ± 0.56 | 1.02 ± 0.46 |
| Arm swing amplitude variability | 0.21 ± 0.16 | 0.18 ± 0.14 |
| Mean cadence, steps/min | 135.0 ± 13.2 | 134.1 ± 14.1 |
| Cadence variability | 0.17 ± 0.17 | 0.16 ± 0.22 |
| Mean movement micro-irregularity, per step | 1.13 ± 0.27 | 1.12 ± 0.33 |
| Movement micro-irregularity variability | 0.31 ± 0.13 | 0.31 ± 0.13 |

Cox regression models adjusted for age, sex, height and BMI showed that during walking, lower arm swing mean amplitude (adjusted Hazard ratio [HR] = 0.55 [0.46, 0.65], P < 0.001), arm swing variability (adjusted HR = 0.75 [0.62, 0.90], P = 0.002), cadence variability (adjusted HR = 0.76 [0.65, 0.90], P = 0.001), movement micro-irregularity (adjusted HR = 0.85 [0.75, 0.97], P = 0.013), and micro-irregularity variability (adjusted HR = 0.80 [0.69, 0.93], P = 0.004) were associated with a higher risk of incident PD (**Figure 1**). In contrast, higher cadence during walking was associated with an increased risk of incident PD (adjusted HR = 1.29 [1.13, 1.47], P < 0.001). During jogging, lower arm swing mean amplitude (adjusted HR = 0.72 [0.58, 0.91], P = 0.005) and arm swing variability (adjusted HR = 0.81 [0.68, 0.97], P = 0.019) were also associated with a higher risk of incident PD. Models with additional adjustment for diabetes mellitus, dystonia, arthrosis, and depression showed similar results (Supplementary Figure 5).

**Figure 1.**
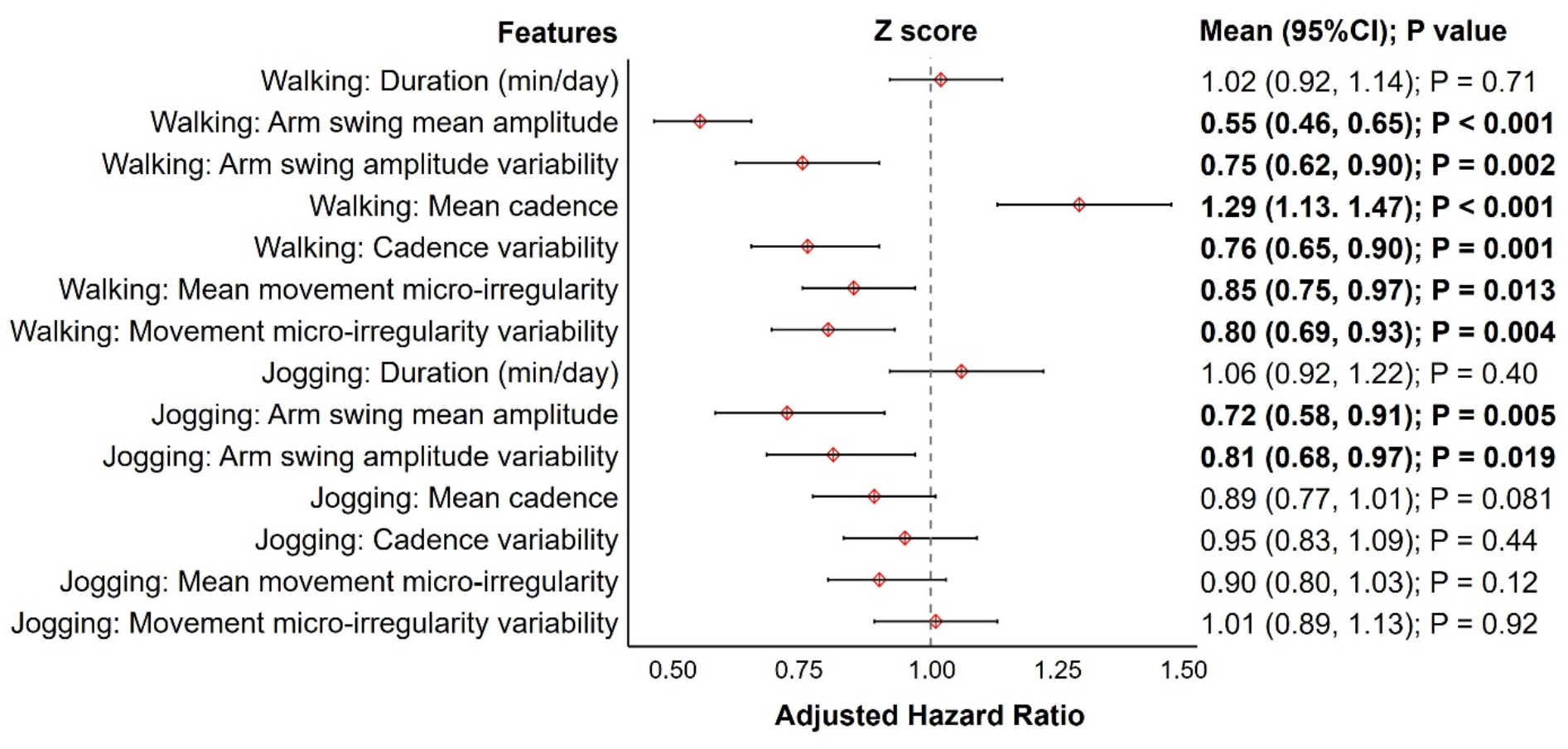
The associations of gait-related motor features with incident PD. Models were estimated with Cox regression analysis model adjusting for age, gender, height, and body mass index. CI, Confidence interval; PD, Parkinson’s disease.

Sensitivity analyses were performed to clarify the interpretation and robustness of these associations (Supplementary Table 4). First, we assessed whether variability associations were influenced by their corresponding mean values. Variability measures were additionally adjusted for their means. Results showed that walking cadence variability remained inversely associated with incident PD (HR, 0.81; 95% CI, 0.67-0.96; P = 0.017), whereas the association with walking arm-swing amplitude variability reversed direction (HR, 1.31; 95% CI, 1.07-1.60; P = 0.008), and associations with movement micro-irregularity variability and jogging arm-swing amplitude variability were attenuated to non-significance (Panel A). Second, to assess whether the association with mean movement micro-irregularity was related to cadence and mean arm-swing amplitude, we first examined correlations among these gait features. Mean movement micro-irregularity was moderately inversely correlated with mean cadence (Spearman ρ = −0.54; P < 0.001) and weakly inversely correlated with mean arm-swing amplitude (ρ = −0.098; P < 0.001). The model was then additionally adjusted for mean cadence and mean arm-swing amplitude, after which the association between mean movement micro-irregularity and incident PD was attenuated to non-significance (HR, 0.93; 95% CI, 0.78–1.09; P = 0.36) (Panel B). Third, considering the potential effect of walking duration, we further adjusted for walking or jogging duration. The results showed that walking mean arm-swing amplitude, arm-swing amplitude variability, mean cadence, cadence variability, and jogging mean arm-swing amplitude remained associated with incident PD (Panel C). Competing-risk analyses accounting for death showed similar effect estimates (Panel D).

Finally, lagged analyses progressively excluding PD diagnoses within 3-8 years showed persistent associations for lower walking mean arm-swing amplitude and higher mean cadence, although estimates became less precise at longer lags. Walking cadence variability remained directionally consistent but was not statistically significant across lag periods, whereas associations with walking arm-swing amplitude variability and jogging mean arm-swing amplitude were less consistent (Supplementary Table 5).

### Gait-related motor features predict incident PD

After excluding walking bouts shorter than 30 seconds, a total of 217 PD cases and 55,903 controls were included for machine learning (ML) survival model analysis. We evaluated the predictive performance of the ML model across prediction horizons from 3 to 7 years (**Table 2**). Prediction horizons beyond 7 years were not calculated because of the substantial reduction in the number of evaluable participants due to censoring (Supplementary Table 6). Across prediction horizons from 3 to 7 years, the gait model showed numerically higher C-index and time-dependent area under the receiver operating characteristic curve (AUROC) than the demographic model, with differences reaching statistical significance at year 7 (Holm-adjusted P < 0.05) (Supplementary Table 7 and Supplementary data 2). The time-dependent area under the precision recall curve (AUPRC) of the gait model was consistently higher than the observed incidence of PD at each prediction horizon (AUPRC, 0.001-0.030 vs. observed PD incidence, 0.048%-0.31%) and was generally higher than that of the demographic model (AUPRC, 0.001-0.005), although differences in AUPRC between the gait and demographic models were not statistically significant at any prediction horizon (Supplementary Tables 6 and 7, Supplementary data 2).

**Table 2.**
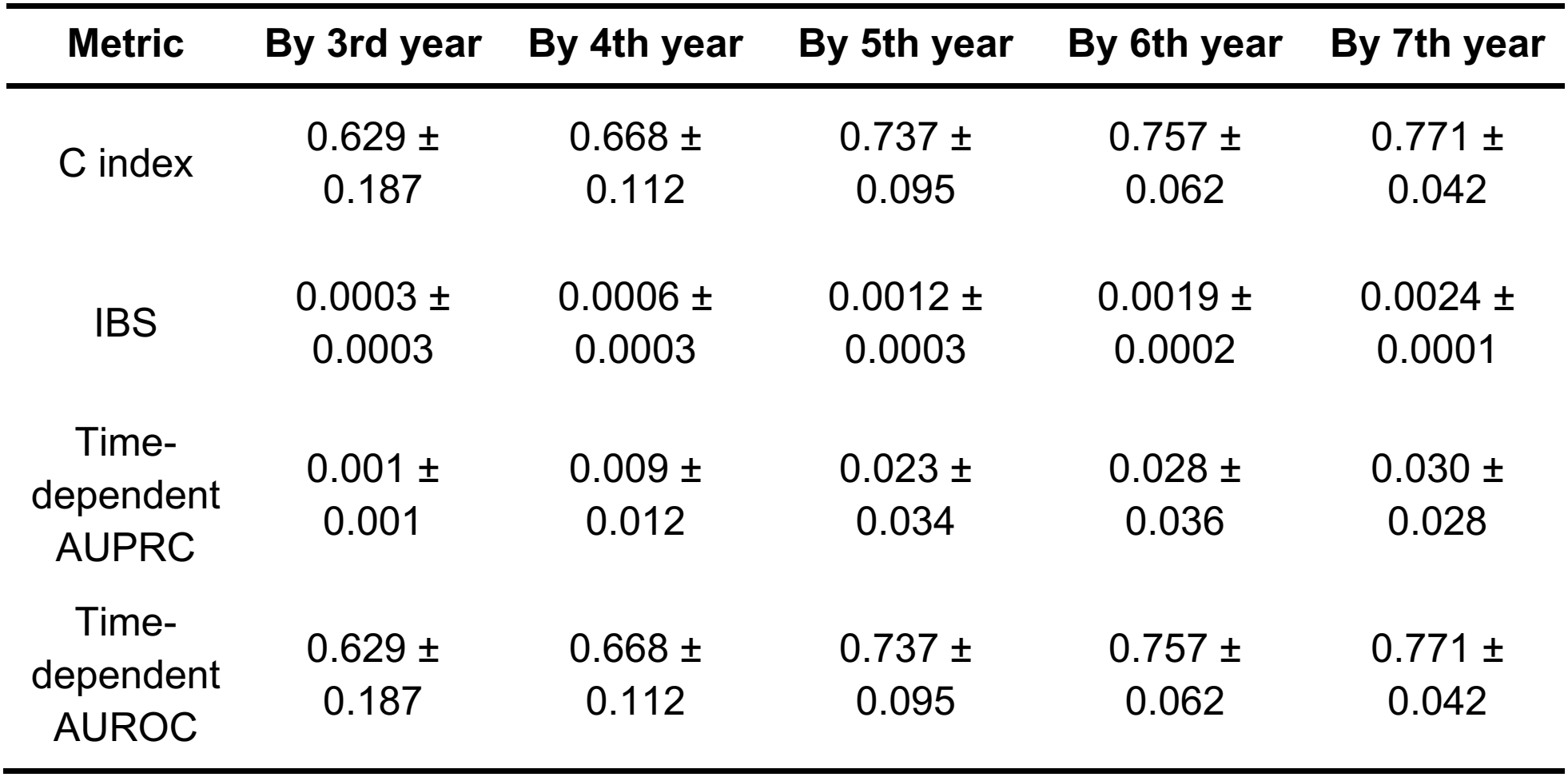
The predictive performance metrics of gait model on incident PD across time. AUROC, area under the receiver operating characteristic curve; AUPRC, Area under the precision recall curve; IBS, Integrated Brier Score; PD, Parkinson’s disease.

Threshold-specific analyses also demonstrated improved identification of individuals who subsequently developed PD (Supplementary Table 8). At the 5-year horizon, among individuals in the top 5% of predicted risk, the gait model increased positive predictive value (PPV) from 0.2% to 0.9% and sensitivity from 6.8% to 30.0% and reduced the number needed to screen from 463.5 to 107.0 compared with the demographic model. At the 7-year horizon, the gait model similarly showed higher PPV and lower numbers needed to screen across the top 1%, 5%, and 10% predicted-risk thresholds. For example, among the top 5% of predicted risk, PPV increased from 0.8% to 1.5%, sensitivity from 14% to 25%, and the number needed to screen decreased from 122.0 to 68.4.

The 24-hour aggregated accelerometry features developed by Schalkamp et al.^15^ showed strong predictive performance, consistent with prior report. Adding the gait features resulted in small numerical improvements in C-index and time-dependent AUROC across the 3- to 7-year prediction horizons (Supplementary Table 7). Time-dependent AUPRC showed no consistent improvement, with values similar between the aggregated accelerometry and combined models across prediction horizons. None of the differences in predictive performance remained statistically significant (Supplementary data 2), suggesting that the comprehensive aggregated accelerometry model may already capture much of the predictive information available from wrist accelerometry, while the gait features may provide complementary clinical interpretability.

## DISCUSSION

In this study, we found that free-living, single wrist-worn accelerometer can detect gait-related motor alterations related to PD in a large population cohort on average 5.5 years prior to diagnosis. Because incident cases within 2 years of accelerometry were excluded and the findings of associations of lower walking arm-swing amplitude and higher cadence remained directionally consistent in additional lagged analyses, observed associations likely reflect motor alterations arising in the pre-diagnostic interval rather than near-diagnosis impairment. Using a validated walking detection model, we analyzed motion patterns during walking with a limited set of explainable, clinically relevant digital markers—arm swing amplitude, movement micro-irregularity and cadence. Our results showed that lower arm swing amplitude and increased cadence showed the most consistent prospective associations with incident PD, whereas associations with variability and movement micro-irregularity were more dependent on the corresponding mean values and related gait characteristics. ML survival models incorporating all gait-related motor features predicted future PD with an AUROC of 0.77 ± 0.04 and AUPRC of 0.03 ± 0.028 by 7 years. A key implication of these findings is that early parkinsonian motor dysfunction may manifest as qualitative alterations in gait dynamics before reductions in overall mobility become apparent. In our cohort, daily walking duration did not differ between incident PD cases and controls, whereas gait-related features showed significant associations with future disease risk. The absence of reduced walking duration in incident PD, contrasted with lower walking duration observed in prevalent PD, suggests that qualitative gait alterations precede measurable reductions in overall mobility. This pattern highlights the potential utility of gait dynamics as early markers even when overall mobility exposure remains preserved. The observed reduction in arm swing amplitude is consistent with emerging basal ganglia dysfunction affecting automatic movement amplitude regulation, while increased cadence may reflect compensatory stride shortening, a recognized feature of parkinsonian gait.^19–21^ Together, these observations support the biological plausibility of wrist-derived gait metrics as early digital biomarkers of pre-diagnostic motor dysfunction. As wearable devices capable of capturing gait signals become increasingly widespread, clinically interpretable gait measures may complement broader accelerometry-based measures and other biomarkers by providing scalable digital phenotypes of subtle motor alterations before PD diagnosis. Such measures could potentially contribute to a two-stage risk-stratification strategy, in which passive digital screening is followed by confirmatory clinical, imaging, or biological assessments to identify individuals most likely to benefit from early-intervention trials.^22,23^

Gait alterations have been described in clinical PD and in prodromal, at-risk groups, such as *LRRK2* mutation carriers,^11^ or patients with RBD.^12,24^ However, most prior studies have required specific motor tasks via an app or staff supervision, or multiple body-worn sensors, which are burdensome and hard to scale.^7^ Others used gyroscope-derived angular velocity, although gyroscopes are now standard in wrist-worn IMUs, accelerometer-only methods remain more broadly applicable, as major validation cohorts (e.g., UKBB) and many devices record linear acceleration alone.^7,15^ In contrast, few studies have used single-wrist linear accelerometers in natural conditions, which has not leveraged the global potential of consumer sleep and fitness trackers. Our model was developed to analyze uninterrupted stable walking periods and was evaluated against video-based annotations spanning a wide range of activities across two datasets. It achieved a sensitivity of 0.590 ± 0.308 and a specificity of 0.956 ± 0.195, with a precision of 0.693 ± 0.337 in non-PD patients. In PD patients, the model showed a sensitivity of 0.628 ± 0.309, a specificity of 0.894 ± 0.128, and a precision of 0.915 ± 0.091. Additionally, based on our walking model, we derived cadence estimates that showed meaningful, although imperfect, agreement with walkway-derived cadence. Accordingly, the detector should not be interpreted as a state-of-the-art method for identifying all walking activity, but as a transparent method for selecting stable bouts suitable for interpretable gait-feature extraction. Together, these validation steps establish that the detected periods reflect genuine walking and that the derived metrics index true gait — the precondition for interpreting the prevalent and incident-PD associations that follow as gait features rather than artifacts of miscellaneous daily movement.

In clinically manifest (prevalent) PD, the same wrist-derived features moved in the directions expected from established parkinsonian gait, providing a clinical grounding for the prospective analysis. Beyond the reduced walking duration noted above, diagnosed patients tended to exhibit higher cadence and lower arm swing amplitude, reflecting the characteristic hypokinetic gait pattern associated with basal ganglia dysfunction.^19,25^ Notably, the reduction in arm swing amplitude was more pronounced in incident than in prevalent PD. One possible explanation for this apparent paradox is the effect of treatment and disease ascertainment. Prevalent patients had already been clinically diagnosed and would typically receive dopaminergic therapy that restores arm swing, whereas incident cases were undiagnosed and untreated at the time of accelerometry, leaving early motor alternation pharmacologically unmasked.

Our findings showed that reduced arm swing and increased cadence are associated with incident PD, consistent with known PD-related changes.^6,11,26^ The association with movement micro-irregularity was less straightforward. The movement micro-irregularity feature was selected based on prior work by others showing increased jerk (lower smoothness) with arm swing in asymptomatic *LRRK2* carriers, a strong risk factor for PD.^11^ In sensitivity analyses, the association between mean movement micro-irregularity and incident PD was attenuated after adjustment for cadence and mean arm-swing amplitude, suggesting that it partly reflects these related gait characteristics rather than an independent motor alteration. Associations with variability also depended on the corresponding mean values: cadence variability remained inversely associated with incident PD after adjustment for mean cadence, whereas the association with arm-swing amplitude variability reversed direction after adjustment for mean arm-swing amplitude, and associations with movement micro-irregularity variability and jogging arm-swing amplitude variability were attenuated to non-significance. These findings highlight the importance of interpreting variability measures in the context of their corresponding mean gait characteristics rather than considering reduced variability as a uniform feature of pre-diagnostic PD. In the present study, variability was derived from gait features measured during sustained, rhythmic walking periods, rather than conventional stride-to-stride variability. This methodological distinction may partly explain differences from previous studies reporting increased gait variability in PD based on stride-level measures.^27^ Notably, the associations of lower walking arm-swing amplitude and higher walking cadence with incident PD remained directionally consistent across progressively longer lag periods, although estimates became less precise at longer lags. This pattern differs from previous findings for accelerometer-derived daily step, for which the association with incident PD attenuated after excluding follow-up periods closer to the time of accelerometer assessment.^28^ Together, these findings suggest that specific gait characteristics, particularly walking arm-swing amplitude and cadence, may capture persistent, subtle motor alterations that are detectable several years before PD diagnosis.

Our findings extend previous work using wearable devices for PD detection.^15,16,29^ By deriving and adopting explainable features restricted to brief periods of everyday walking, we demonstrate the utility of novel digital markers for early PD risk prediction, which could potentially be used for monitoring and combined with other accelerometry-based or multimodal approaches. This gait-centered approach complements prior studies focusing on other aspects of motion and behaviors, including non-gait,^11^ sleep,^30^ tremor,^13,14^ 24h rest-activity rhythms,^31^ or broader aspects of mobility data.^15,32^ More recently, Pelicioni et al. demonstrated that wrist-derived measures of free-living walking behavior, including daily step count, walking speed, step regularity, walking-bout characteristics, and arm-position behavior, were associated with subsequent PD diagnosis in the UKBB.^33^ In contrast to this broader characterization of mobility and walking behavior, our study focuses on a limited set of quantitative gait characteristics derived from sustained walking periods, particularly arm-swing amplitude and cadence. Notably, our continuous measure of arm-swing amplitude provides a distinct characterization of arm movement during walking from the arm-position classifications used by Pelicioni et al.^33^ Together, these findings support the utility of wrist accelerometry for detecting pre-diagnostic motor alterations, while our results provide additional granularity and clinical interpretability through specific walking-derived phenotypes. In additional model comparisons, adding gait-related features to a comprehensive 24-hour aggregated accelerometry model resulted in only minimal numerical improvements in predictive performance. This may reflect overlap in the motor information captured by the two feature sets, as broader accelerometry measures may indirectly capture gait-related activity, as well as the already strong performance of the comprehensive aggregated feature set, leaving limited room for further improvement. Nevertheless, our gait-related features provide a parsimonious and physiologically interpretable characterization of specific motor alterations associated with future PD. By validating our predictive models in the large and well-characterized UKBB cohort, we demonstrate scalability of this approach, supporting the potential real-world application of single wrist accelerometry for early PD risk stratification. In addition, a recent study demonstrated that wearable sensor-based gait features derived from lab-based tasks are associated with PD phenoconversion in iRBD patients.^34^ Our free-living single-wrist accelerometry pipeline potentially provides a scalable approach for monitoring disease progression in iRBD.

Our study has several strengths. First, it includes the validation of a walking detection model. Second, unlike prior work that often relied on black-box approaches, we focused on a limited set of clinically grounded, hypothesis-driven features directly linked to known PD-related motor alterations, enhancing interpretability and clinical relevance. Third, we showed that an average of just 16–17 min/day of sustained, rhythmic walking extracted from continuous free-living wrist accelerometry is sufficient to capture core early motor manifestations of the neurodegenerative process. Because these gait features are derived passively under free-living conditions without requiring dedicated gait assessments or supervised testing, this approach remains practical and scalable for large-scale population studies.

Several limitations should be acknowledged. First, although cadence showed a good correlation with gold-standard measures, motor features related to arm swing could not be validated against gold-standard assessments, such as video-based motion analysis. Second, our detector analyzes only sustained, rhythmic walking and captures a small fraction of total daily ambulation.^35^ The short-bout and dual-task walking, excluded here, places greater demand on movement automaticity, where pre-diagnostic deficits may be most apparent. Future work could use representation-learning approaches to characterize gait across a broader range of free-living contexts. Third, because PD initially affects arm swing asymmetrically and UK Biobank data are from a single (dominant) wrist, our algorithm could not assess asymmetry, potentially reducing sensitivity for early changes. Fourth, although our gait survival model demonstrated good predictive performance using internal cross-validation within the UKBB cohort, it has not been externally validated. Future studies should evaluate the model in independent cohorts with diverse populations and wearable devices to determine its generalizability. Fifth, we could not fully account for the potential effects of medications. Antidopaminergic medication use before diagnosis was reported by only one of the 328 participants who developed incident PD (Field 20003), precluding meaningful adjustment. Sixth, horizon-specific performance measures were calculated by excluding participants censored before each prediction horizon rather than using time-to-event methods that account for censoring. This approach may introduce selection bias, particularly at longer prediction horizons where more participants are censored. Finally, recent evidence from the UKBB suggests that PD diagnoses in electronic health records are often recorded 5-7 years after the self-reported diagnosis, potentially leading to delayed case ascertainment.^36,37^ Although we excluded participants diagnosed within two years of accelerometry assessment and performed additional lagged analyses, some participants may still have had clinically diagnosed but not yet electronically recorded PD at baseline.

In conclusion, free-living, single-wrist accelerometry captures clinically interpretable gait dynamics that are altered years before PD diagnosis. These walking-derived digital markers may complement broader accelerometry-based measures by providing scalable phenotypes of pre-diagnostic motor alterations, warranting prospective validation and further evaluation alongside clinical, imaging, and biological markers of PD.

## METHODS

### Study design and datasets

This study consists of two phases. In Phase 1, we validated the walking-bout detector using the Capture-24 accelerometry dataset (n = 151) and WearGait-PD Dataset (n = 185).^38,39^ To validate the derived gait-related motor features, the wrist-derived cadence was compared against standardized in-clinic gait measures from the WearGait-PD dataset. Since no corresponding gold-standard measures of arm swing or movement micro-irregularity were available, these features were not directly validated against reference data. In Phase 2, we applied our model to the UKBB dataset (n = 74,147) to examine the associations of gait-related motor features with prevalent and incident PD compared to control subjects (UKBB project application ID: 97043). **Figure 2** shows the schematic overview of this study.

**Figure 2.**
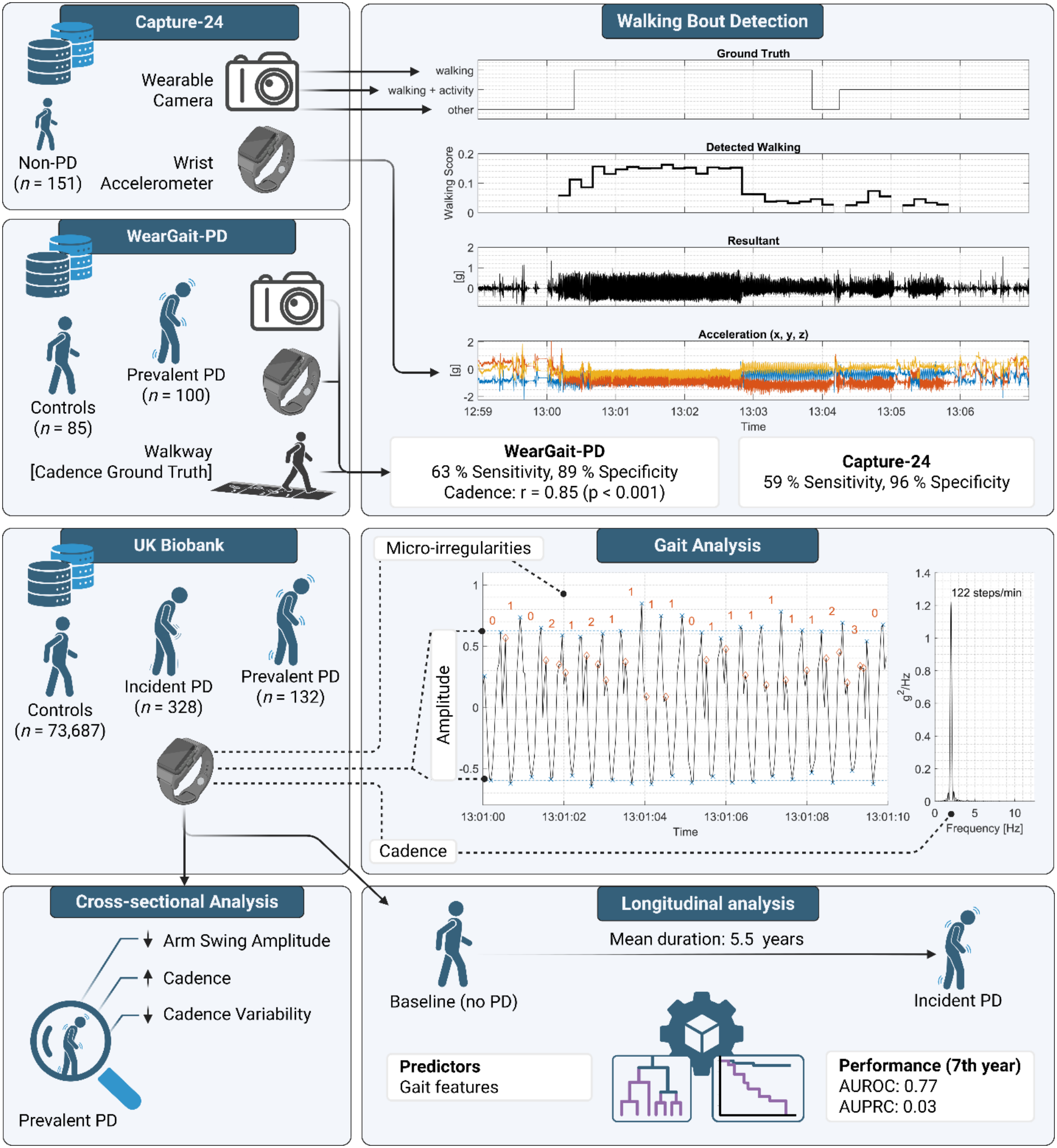
Schematic diagram of this study. PD, Parkinson’s disease. Created with BioRender (https://www.biorender.com/).

### Capture-24 Dataset

The Capture-24 dataset is a publicly available dataset of 151 adult subjects from Oxfordshire, UK, who wore a wrist accelerometer (AX3, Axivity Ltd.) on their dominant hand for at least 24 hours under free-living conditions.^38^ All subjects in this study signed an informed consent form. The study was approved by the University of Oxford Inter-Divisional Research Ethics Committee (Reference SSD/CUREC1A/13–262). Activity annotations were obtained through concurrent use of wearable cameras and time-use diaries, providing ground truth labels for walking and other activities. These annotations were used to evaluate a supervised walking detection model based on acceleration data. In total, 3,883 hours of accelerometer data were collected, of which 2,562 hours (16 h 58 min per subject) were annotated with 206 annotations. Because the primary objective of this analysis was to assess the model’s ability to identify periods of walking, and given that extended, unobstructed walking may be limited or even absent on some days, the annotations were divided into three categories: (1) “walking” (11 annotations considered variations of walking); (2) “walking + any other activity” (29 annotations considered mixed walking, e.g., walking while shopping or cleaning) which adds non-gait movements; and (3) “other” (166 other types of activities not involving walking) (see Supplementary data 1 for grouping details).

### WearGait-PD Dataset

The WearGait-PD dataset is a publicly available, multi-modal clinical gait dataset comprising individuals with PD and age-matched control subjects.^39^ Written informed consent was obtained from all participants. All data were collected under the Johns Hopkins School of Medicine IRB00234370 with an IRB Authorization Agreement (95-CDRH-2021-12-18) and VA IRB01702255 with an IRB Authorization Agreement (2023-CDRH-095). In total, the dataset included 185 subjects (100 PD and 85 control subjects), with a mean age of 70.3 ± 9.4 years and a balanced sex distribution (Supplementary Table 9 for an overview of demographics and clinical data). Subjects underwent standardized in-clinic gait and balance assessments while wearing multiple body-mounted inertial sensors (including bi-lateral wrist accelerometers), alongside comprehensive clinical evaluations. The accelerometers were the MTw Awinda inertial measurement units, which internally sampled at 1000 Hz, subsequently performed postprocessing, and transmitted data at 100 Hz.^39^ Moreover, walking tasks were carried out on a 16-foot x 2-foot ProtoKinetics Zeno™ Walkway Gait Analysis System, which precisely captures each step. As a gold standard for cadence estimation, we used the cadence derived from Protokinetics Movement Analysis Software (PKMAS) 6.00c3, which was publicly available.

For the present study, we included data from the free-walking task (n = 58) and the self-paced and hurried-pace walking task with walkway-derived cadence (n = 129). Data from three subjects were excluded in the self- and hurried pace walking tasks due to reporting misalignment of data. Subjects using an assistive walking device during testing were excluded in the free-walking task analysis (n = 2) and self- and hurried-pace walking task (n = 8). Finally, free-walking task data from 56 subjects (35 patients with PD and 21 controls) were used to validate the walking detection model, and self-paced and hurried-pace walking task data from 118 subjects (62 patients with PD and 56 controls) were used to compare cadence derived from wrist accelerometry with that from walkway-based walking tasks. Activity annotations were created based on synchronized video data.

### UKBB Dataset

The UKBB is a large, population-based prospective cohort study comprising over 500,000 subjects aged 40–69 years at recruitment (2006–2010). Subjects provided informed consent, and ethical approval was obtained from Research Ethics Committee (reference 16/NW/0274). In this study, we identified individuals with prevalent PD (diagnosed on or before the date of accelerometer collection; field 90003) and incident PD (diagnosed at any point during follow-up) using algorithmically defined UKBB variables that combine self-reported diagnoses with ICD-10 coded medical records to determine the first PD diagnosis date (field 42032).^31^ Because PD ascertainment relied on algorithmic definitions derived from self-report and diagnostic codes, some degree of outcome misclassification is possible and would likely attenuate observed associations.

Control subjects were defined as individuals without any neurological disease recorded in ICD-10 (field 41270, codes G00–G99) or ICD-9 (field 41271, codes 320–389). From the pool of control subjects, we randomly selected controls in a 1:3 ratio (case: control) for patients with prevalent PD (n = 132), matched on age, gender, height, and body mass index (BMI) using the R package *MatchIt*. Because height and BMI affect wrist movements during walking, subjects with missing height or BMI values were excluded from the analysis.

### Accelerometer data

Between 2013 and 2015, a subset of 102,216 subjects wore an Axivity AX3 (Axivity Ltd, Newcastle, UK) accelerometer device set to 100Hz resolution on their dominant wrist continuously for 7 days. Among them, subjects with unreliable accelerometry data were excluded if the data showed: abnormal file size (field 90002), poor quality or insufficient wear time (field 90015), poor device calibration (field 90016), recalibration using data from a different participant (field 90017), daylight saving time crossover (field 90018), interrupted recording periods (field 90180), or recording errors identified as statistical outliers (Q3 + 1.5 × IQR) (field 90182).^40^ After applying all above criteria, data from 74,147 (132 prevalent PD, 328 incident PD, 73,687 controls) subjects with clean, high-quality wrist accelerometer data was retained for gait analysis. **Figure 3** shows the flowchart of UKBB subjects used for analyses.

**Figure 3.**
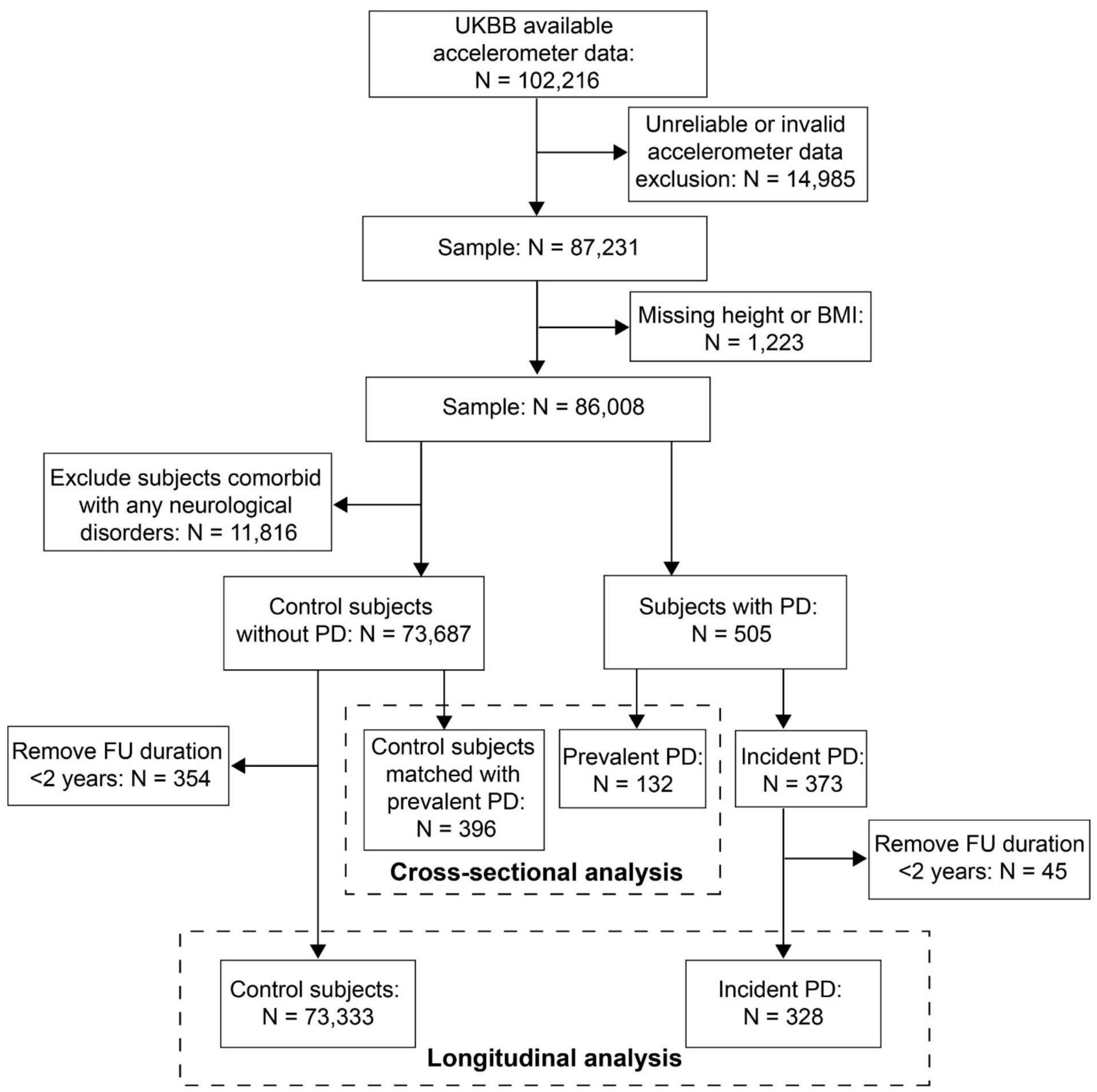
Flowchart of UKBB participants in this study. BMI, Body mass index; FU, Follow up; PD, Parkinson’s disease; UKBB, UK Biobank.

### Walking bout detector

We previously developed a walking bout detector designed to identify sustained, rhythmic (stable’) ambulation (originally calibrated for bouts ≥1 min). In the present study, we analyzed detected bouts lasting ≥30 s to increase yield while retaining the detector’s autocorrelation-based detection periodicity criteria. Accordingly, detected bouts represent sustained, regular gait, rather than the brief, intermittent, or activity-embedded walking that accounts for much of free-living ambulation.^18,41^ This approach was designed to prioritize segments from which simple, interpretable measures of cadence, arm swing, and movement irregularity could be estimated reliably, rather than to capture all walking activity.

In brief, the detector was based on AX-6 (Axivity, Ltd, Newcastle, UK) actigraphy data from eight healthy volunteer adult subjects, 3 females and 5 males aged 26 to 46 (32.3 ± 7.2) years. Subjects were instructed to follow their usual routines and mark the start and end times of any continuous walking bout lasting more than a minute. Our algorithm computed a Walking Score based on the maximum autocorrelation function (ACF) of the acceleration magnitude within a lag of 0.3 to 4 seconds. Based on an optimized empirical threshold in our previous study,^18^ walking bouts were detected if the walking score was above an optimized threshold of 0.01728 and the maximum normalized autocorrelation was above 0.5. The initial threshold calibration was derived from a small convenience sample; however, detector performance was subsequently validated in two independent datasets spanning younger free-living adults without PD (Capture-24) and older individuals with PD (WearGait-PD), supporting generalizability across age ranges and clinical status.

### Gait Analysis Pipeline

From detected walking bouts, we extracted three PD-related motor features, selected based on prior literature and clinical observations: arm swing amplitude (range of motion, typically reduced by rigidity and/or bradykinesia), cadence (steps/min, often increased in PD due to shorter stride length and the need to maintain walking speed), and movement micro-irregularity.

The walking cadence was extracted for each 10-second window by computing the fast Fourier transform with 2^10^ points of the ACF and finding the peak frequency. The arm swing mean amplitude was computed by detecting peaks in the acceleration magnitude with a minimum distance of 75 % of the reciprocal of the cadence, which was extracted for both positive and negative peaks, corresponding to ipsilateral and contralateral steps. The arm swing amplitude for a 10-second window was then defined as the difference in the median between positive and negative peaks of acceleration magnitude. Movement micro-irregularity was computed on a per-step basis, defined as the number of smaller local maxima occurring between the detected peaks.

For each walking bout, the average and standard deviation (SD) across 10-second non-overlapping windows were computed. In the present study, periods of ambulation ≥ 30 seconds were analyzed requiring at least ≥12 h/day wear time. Based on the detected cadence, features of each bout were averaged within two categories: walking (60 – 120 steps/min) or jogging (120 – 200 steps/min). Finally, the average daily duration was computed for walking and jogging.

### Walking detector validation

Given that detector thresholds were initially calibrated in a small convenience sample, we evaluated performance in two independent datasets (Capture-24 and WearGait-PD). In the Capture-24 dataset, we selected all plausible detected walking bouts which cadence would range between 40 and 220 steps/min. Comparisons were made per 1-second interval when labels were available. We made two comparisons using the “walking” or “walking + activity” as positive labels while “other” was considered negative labels. To evaluate the agreement, we computed the sensitivity (recall), specificity, and precision across all 1-second intervals per subject, which we report using the mean and SD across subjects.

In the WearGait-PD, the walking detector was implemented with a sliding 10-second window with 1-second increments to better fit the short walking bouts in the dataset. Similarly, in the free walking task, we combined activity categories into walking, walking + activity (comprised of “OpenDoor”, “Stairs”, and “Turn”), and other (comprised of “Standing” and “Chair”).

### Statistical analysis

Continuous variables were summarized as means ± SD, while categorical variables were presented as number (percentages). The normality of continuous data was assessed by the Shapiro-Wilk test and the Normal Q-Q plots. For continuous variables, independent t-tests or non-parametric tests were used as appropriate. Chi-square tests or Fisher’s exact tests were applied for categorical comparisons. Gait features were compared between prevalent PD and matched control subjects using linear regression models.

Cox proportional hazards regression models were performed to investigate the associations between gait features and incident PD with R packages ‘survminer’ and ‘survival’. HRs and 95% CIs were calculated. We conducted models with different adjustments. Model 1 was adjusted for age, gender, height, and BMI. Models 2 was additionally adjusted for diabetes mellitus, dystonia, arthrosis, and depression. The endpoint event was incident PD, and the follow-up duration was calculated as the time from accelerometry data collection to PD diagnosis. To reduce risk of including subjects with clinically manifest but as-yet undiagnosed PD (e.g., due to diagnostic delay or incomplete ascertainment), we excluded incident PD cases within two years of accelerometer assessment. This lagged-case exclusion reduces the likelihood that observed associations reflect baseline, clinically overt disease and supports interpretation of the detected gait alterations as pre-diagnostic motor characteristics. For individuals who did not develop PD, the follow-up duration was calculated as the time from accelerometry data collection to the censoring date, which was defined as either the date of death or the medical record censor date of October 31, 2022.

Several sensitivity analyses were conducted to evaluate the robustness and interpretation of the observed associations. First, variability measures were additionally adjusted for their corresponding mean values to assess whether associations with variability were independent of mean gait characteristics. Second, spearman correlation analyses were performed to examine the relationships of mean movement micro-irregularity with mean cadence and mean arm-swing amplitude. Mean movement micro-irregularity was then additionally adjusted for mean cadence and mean arm-swing amplitude in the Cox regression model to assess whether its association with incident PD was independent of these related gait characteristics. Third, gait features that remained associated with incident PD after these analyses were additionally adjusted for walking or jogging duration, as appropriate; models of variability measures retained adjustment for their corresponding mean values. Fourth, to account for death as a competing event that could preclude subsequent PD diagnosis, Fine-Gray subdistribution hazard regression was performed with full covariate adjustment, treating mortality as a competing event (using R packages ‘cmprisk’). To further assess whether the observed associations were driven by participants who converted to PD relatively soon after baseline, we performed lagged analyses using fully adjusted Cox proportional hazards regression models, progressively excluding participants diagnosed with PD within 3, 4, 5, 6, 7, and 8 years of baseline accelerometer assessment. All statistical analyses were performed using SPSS version 27.0 (IBM, Armonk, NY) and R software (version 4.4.0). A two-tailed p value < 0.05 indicated statistical significance. Where multiple comparisons were performed, P values were adjusted using the Benjamini–Hochberg FDR procedure.

### Machine learning (ML) survival model

We used survival random forest models to explore the predictive values of gait features in combination with demographic features (age, gender, height, and BMI) for future PD. The survival random forest is a decision-tree-based ML algorithm that uses an ensemble of survival trees to model time-to-event outcome.^42,43^ It accounts for censoring and can capture complex, non-linear relationships between predictors and survival. Model validation was performed using nested five-fold stratified cross-validation. In each outer fold, 80% of the data were used for model training and hyperparameter optimization, while the remaining 20% were reserved exclusively for performance evaluation. Hyperparameters were optimized within the training fold using Bayesian optimization implemented with Optuna.^44^ The optimized model was retrained on the entire outer training fold and evaluated on the corresponding held-out test fold. Performance metrics were averaged across the five outer test folds. The optimized hyperparameters across the folds were: n_estimators=1200, min_samples_split=5, and min_samples_leaf=2. All model training and validation were performed in Python (3.10.0) using the ‘scikit-survival’ package (version 0.27.0). The performances of ML models were evaluated using the C-index, the Integrated Brier Score (IBS), time-dependent AUPRC, and time-dependent AUROC.^45–47^ The C-index and Integrated Brier Score are widely used metrics for assessing time-to-event model performance. A higher C-index indicates better concordance, whereas a lower IBS reflects higher predictive accuracy. Given the severe class imbalance in the dataset, time-dependent AUPRC was also used to better capture model performance in the context of rare event prediction. Two models were trained as comparators: (1) a demographic model including only demographic features (age, gender, height, and BMI); (2) a model recently developed by Schalkamp et al^15^ using 24-hour aggregated accelerometry features. Finally, we evaluated a combined model incorporating both gait-related and aggregated 24-hour accelerometry features. For all horizon-specific performance analyses, participants who developed PD by the specified prediction horizon or remained under observation without PD through that horizon were included, whereas participants censored before the prediction horizon without a PD event were excluded. PD status at each horizon was treated as a binary outcome among these evaluable participants. Accordingly, all reported horizon-specific performance metrics including the C-index, IBS, AUROC, AUPRC, PPV, NPV, sensitivity, specificity, and number needed to screen were calculated using standard binary classification methods applied to evaluable participants at each prediction horizon.

## Data availability

Data from the UK Biobank are available to researchers on application to the UK Biobank (https://www.ukbiobank.ac.uk/). The Capture-24 is publicly available and can be accessed from (https://ora.ox.ac.uk/objects/uuid:99d7c092-d865-4a19-b096-cc16440cd001). The WearGait-PD is publicly available and can be accessed from (https://cdrh-rst.fda.gov/weargait-pd-wearables-dataset-gait-parkinsons-disease-and-age-matched-controls).

## Code availability

The walking detector model was uploaded to: (https://github.com/dtu-digital-health/wrist_acc_walking_detector). The machine learning model was uploaded to: (https://github.com/sajiladw/Gait_ML_Model)

## Acknowledgements

This study was funded by the Department of Neurology at the Icahn School of Medicine at Mount Sinai, New York, NY (0248-2316). The funder of the study had no role in study design, data collection, data analysis, data interpretation, or writing of the report.

## Author contributions

L.Z., A.B.K., and E.D. contributed to the conception and design of the study. L.Z, A.B.K, and E.D wrote the main paper. L.Z., A.B., S.W., G.R.M., K.H.R., Y.X., S.M., K.G., A.P., F.M.E., A.B.K., and E.D handled data analysis and interpretation. All authors have reviewed and approved the final paper.

