## Supplementary Materials for "Free-living wrist accelerometry detects gait alterations years before Parkinson’s disease diagnosis in a population cohort"

**Supplementary Table 1. Walking detection performance computed per 1-second interval and reported as mean ± standard deviation across age and gender subgroups in the Capture24 dataset (n = 151 participants).**

| | Sensitivity | Specificity[#] | Precision |
|---|---|---|---|
| **Walking** | | | |
| Age range [years] | | | |
| 18 – 29 | 0.653 ± 0.317 | 0.927 ± 0.254 | 0.702 ± 0.344 |
| 30 – 37 | 0.494 ± 0.302 | 0.969 ± 0.162 | 0.686 ± 0.363 |
| 38 – 52 | 0.639 ± 0.284 | 0.968 ± 0.161 | 0.694 ± 0.322 |
| 53+ | 0.531 ± 0.313 | 0.937 ± 0.238 | 0.686 ± 0.363 |
| Gender | | | |
| Female | 0.575 ± 0.317 | 0.935 ± 0.240 | 0.673 ± 0.344 |
| Male | 0.600 ± 0.303 | 0.978 ± 0.136 | 0.706 ± 0.337 |
| **Walking + Activity** | | | |
| Age range [years] | | | |
| 18 – 29 | 0.116 ± 0.132 | 0.927 ± 0.254 | 0.511 ± 0.359 |
| 30 – 37 | 0.056 ± 0.064 | 0.969 ± 0.162 | 0.419 ± 0.336 |
| 38 – 52 | 0.097 ± 0.088 | 0.968 ± 0.161 | 0.515 ± 0.275 |
| 53+ | 0.081 ± 0.098 | 0.937 ± 0.238 | 0.579 ± 0.290 |
| Gender | | | |
| Female | 0.088 ± 0.105 | 0.935 ± 0.240 | 0.481 ± 0.318 |
| Male | 0.091 ± 0.098 | 0.978 ± 0.136 | 0.547 ± 0.329 |

[#] The data was calculated against non-walking behaviors.

**Supplementary Table 2. Walking detection performance per 1-second interval and reported as mean ± standard deviation for controls and PD with sex subgroups in the WearGait-PD dataset (n = 56 participants).**

| | | | **Walking** | | **Walking + Activity** | | **Other** |
| --- | --- | --- | --- | --- | --- | --- | --- |
| **Group** | **n** | | **Sensitivity** | **Precision** | **Sensitivity** | **Precision** | **Specificity** |
| **PD** | 35 | L | 0.593 ± 0.364 | 0.922 ± 0.096 | 0.427 ± 0.343 | 0.672 ± 0.279 | 0.904 ± 0.131 |
| | | R | 0.628 ± 0.309 | 0.915 ± 0.091 | 0.429 ± 0.342 | 0.583 ± 0.270 | 0.894 ± 0.128 |
| **PD (female)** | 11 | L | 0.586 ± 0.394 | 0.926 ± 0.111 | 0.474 ± 0.338 | 0.730 ± 0.298 | 0.913 ± 0.118 |
| | | R | 0.701 ± 0.255 | 0.903 ± 0.117 | 0.476 ± 0.343 | 0.597 ± 0.293 | 0.879 ± 0.115 |
| **PD (male)** | 24 | L | 0.597 ± 0.359 | 0.920 ± 0.090 | 0.406 ± 0.351 | 0.642 ± 0.271 | 0.900 ± 0.139 |
| | | R | 0.594 ± 0.331 | 0.921 ± 0.076 | 0.407 ± 0.347 | 0.576 ± 0.266 | 0.901 ± 0.136 |
| **Control** | 21 | L | 0.750 ± 0.236 | 0.854 ± 0.091 | 0.646 ± 0.360 | 0.479 ± 0.223 | 0.841 ± 0.140 |
| | | R | 0.765 ± 0.262 | 0.871 ± 0.095 | 0.683 ± 0.313 | 0.541 ± 0.188 | 0.852 ± 0.125 |
| **Control (female)** | 8 | L | 0.783 ± 0.264 | 0.827 ± 0.070 | 0.719 ± 0.368 | 0.402 ± 0.191 | 0.796 ± 0.138 |
| | | R | 0.857 ± 0.199 | 0.858 ± 0.091 | 0.775 ± 0.324 | 0.496 ± 0.099 | 0.815 ± 0.136 |
| **Control (male)** | 13 | L | 0.730 ± 0.226 | 0.871 ± 0.101 | 0.601 ± 0.363 | 0.526 ± 0.235 | 0.868 ± 0.139 |
| | | R | 0.709 ± 0.286 | 0.880 ± 0.100 | 0.627 ± 0.306 | 0.572 ± 0.229 | 0.876 ± 0.118 |

**Abbreviation:** PD, Parkinson’s disease.

**Supplementary Table 3. Demographics and gait-related motor features among prevalent Parkinson’s disease patients and control subjects.**

| | Control (N = 396) | Prevalent PD (N = 132) | P value | Adjusted P value | FDR-adjusted P value |
|---|---|---|---|---|---|
| **Demographics** | | | | | |
| Age, year | 67.5 ± 6.3 | 67.7 ± 6.3 | $0.63^{\#}$ | - | - |
| Male, n (%) | 242 (61.1) | 76 (57.6) | $0.47^{\#}$ | - | - |
| Height, cm | 170.0 ± 9.0 | 169.9 ± 10.3 | $0.86^{\#}$ | - | - |
| Body mass index | 26.6 ± 3.9 | 26.6 ± 4.8 | $0.59^{\#}$ | - | - |
| Smoking | **N = 392** | **N = 128** | $0.094^{\#}$ | - | - |
| Never | 214 (54.6) | 79 (61.7) | - | - | - |
| Previous smoker | 150 (38.3) | 46 (35.9) | - | - | - |
| Current smoker | 28 (7.1) | 3 (2.3) | - | - | - |
| Alcohol drinking | **N = 393** | **N = 128** | $0.77^{\#}$ | - | - |
| Never | 12 (3.1) | 4 (3.1) | - | - | - |
| Previous alcohol drinker | 13 (3.3) | 6 (4.7) | - | - | - |
| Current alcohol drinker | 368 (93.6) | 118 (92.2) | - | - | - |
| **Clinical comorbidities** | | | | | |
| Diabetes mellitus, n (%) | 27 (6.8) | 10 (7.6) | $0.77^{\#}$ | - | - |
| Dystonia, n (%) | 0 (0) | 8 (6.1) | $\mathbf{<0.001}^{\#}$ | - | - |
| Arthrosis, n (%) | 77 (19.4) | 49 (37.1) | $\mathbf{<0.001}^{\#}$ | - | - |
| Depression, n (%) | 15 (3.8) | 24 (18.2) | $\mathbf{<0.001}^{\#}$ | - | - |
| **Gait-related motor features** | | | | | |
| **‘Walking’ features, duration ≥30 s** | **N = 383** | **N = 107** | | | |
| Duration, min/day | 16.9 ± 14.9 | 10.6 ± 11.2 | $\mathbf{<0.001}^{\$}$ | $\mathbf{<0.001}^{\$}$ | **0.012** |
| Arm swing mean amplitude | 0.86 ± 0.13 | 0.84 ± 0.18 | $0.11^{\$}$ | $0.085^{\$}$ | 0.23 |
| Arm swing amplitude variability | 0.11 ± 0.05 | 0.11 ± 0.05 | $0.39^{\$}$ | $0.54^{\$}$ | 0.64 |

| | | | | | |
|---|---|---|---|---|---|
| Mean cadence, min | 106.9 ± 6.2 | 108.3 ± 6.2 | **0.03[$]** | 0.061[$] | 0.23 |
| Cadence variability | 0.09 ± 0.07 | 0.07 ± 0.04 | **0.013[$]** | **0.048[$]** | 0.23 |
| Mean movement micro-irregularity, per step | 1.5 ± 0.40 | 1.6 ± 0.39 | 0.56[$] | 0.55[$] | 0.64 |
| Movement micro-irregularity variability | 0.34 ± 0.16 | 0.32 ± 0.13 | 0.17[$] | 0.33[$] | 0.58 |
| **‘Jogging’ features, duration ≥30 s** | N = 268 | N = 69 | | | |
| Duration, min/day | 7.0 ± 9.2 | 5.4 ± 5.8 | 0.17[$] | 0.40[$] | 0.62 |
| Arm swing mean amplitude | 1.1 ± 0.54 | 1.1 ± 0.48 | 0.27[$] | 0.61[$] | 0.66 |
| Arm swing amplitude variability | 0.22 ± 0.19 | 0.21 ± 0.19 | 0.58[$] | 0.91[$] | 0.91 |
| Mean cadence, min | 137.2 ± 15.2 | 135.4 ± 14.9 | 0.38[$] | 0.52[$] | 0.64 |
| Cadence variability | 0.19 ± 0.19 | 0.15 ± 0.14 | 0.094[$] | 0.099[$] | 0.23 |
| Mean movement micro-irregularity, per step | 1.2 ± 0.28 | 1.2 ± 0.33 | 0.49[$] | 0.32[$] | 0.58 |
| Movement micro-irregularity variability | 0.32 ± 0.16 | 0.28 ± 0.08 | 0.064[$] | 0.08[$] | 0.23 |

Data was presented as mean ± SD or n (%).

[#]P value was generated by non-parametric test or chi-square test.

[$]P value was generated by linear regression model with or without adjustment of smoking status, alcohol status, diabetes mellitus, dystonia, arthrosis, and depression. P values were adjusted for multiple comparisons using the Benjamini–Hochberg false discovery rate (FDR) procedure.

**Abbreviation:** PD, Parkinson’s disease.

**Supplementary Table 4. Sensitivity analyses of the associations between gait-related motor features and incident Parkinson's disease.**

| | Gait features | Reference model HR (95% CI) | Additional adjustment | Adjustment HR (95% CI) | P value |
|---|---|---|---|---|---|
| **Panel A: Variability measures adjusted for their corresponding mean values** | Walking: Arm swing amplitude variability | **0.76 (0.63, 0.92)** | Walking: Arm swing mean amplitude | **1.31 (1.07, 1.60)** | **0.008** |
| | Walking: Cadence variability | **0.75 (0.63, 0.89)** | Walking: Mean cadence | **0.81 (0.67, 0.96)** | **0.017** |
| | Walking: Movement micro-irregularity variability | **0.80 (0.69, 0.90)** | Walking: Mean movement micro-irregularity | 0.85 (0.72, 1.02) | 0.078 |
| | Jogging: Arm swing amplitude variability | **0.83 (0.70, 0.98)** | Jogging: Arm swing mean amplitude | 0.94 (0.76, 1.18) | 0.61 |
| **Panel B: Micro-irregularity adjusted for other gait characteristics** | Walking: Mean movement micro-irregularity | **0.83 (0.73, 0.94)** | Walking: Arm swing mean amplitude + Mean cadence | 0.93 (0.78, 1.09) | 0.36 |
| **Panel C: Gait features additionally adjusted for activity duration** | Walking: Arm swing mean amplitude | **0.57 (0.48, 0.68)** | Walking Duration | **0.55 (0.47, 0.66)** | **<0.001** |
| | Walking: Arm swing amplitude variability[†] | **1.31 (1.07, 1.60)** | Walking Duration | **1.38 (1.13, 1.68)** | **0.001** |
| | Walking: Mean cadence | **1.30 (1.14, 1.48)** | Walking Duration | **1.31 (1.15, 1.49)** | **<0.001** |
| | Walking: Cadence variability[†] | **0.81 (0.67, 0.96)** | Walking Duration | **0.83 (0.70, 0.99)** | **0.037** |
| | Jogging: Arm swing mean amplitude | **0.75 (0.60, 0.94)** | Jogging Duration | **0.73 (0.58, 0.91)** | **0.006** |

| | **Gait features** | **Reference model HR (95% CI)** | **Sensitivity analysis** | **Sensitivity analysis estimate (95% CI)** | **P value** |
|---|---|---|---|---|---|
| **Panel D: Competing risk analysis** | Walking: Arm swing mean amplitude | **0.55 (0.47, 0.66)** | Death as competing event | **0.56 (0.45, 0.70)** | **<0.001** |
| | Walking: Arm swing amplitude variability† | **1.38 (1.13, 1.68)** | Death as competing event | **1.39 (1.06, 1.81)** | **0.017** |
| | Walking: Mean cadence | **1.31 (1.15, 1.49)** | Death as competing event | **1.31 (1.13, 1.53)** | **<0.001** |
| | Walking: Cadence variability† | **0.83 (0.70, 0.99)** | Death as competing event | 0.84 (0.69, 1.01) | 0.069 |
| | Jogging: Arm swing mean amplitude | **0.73 (0.58, 0.91)** | Death as competing event | **0.73 (0.55, 0.98)** | **0.037** |

HRs are expressed per 1-SD increase in each gait feature. All models were adjusted for age, sex, height, body mass index, diabetes mellitus, dystonia, arthrosis, and depression. Panel A additionally adjusted variability measures for their corresponding mean values. Panel B additionally adjusted movement micro-irregularity for mean cadence and mean arm-swing amplitude. Panel C additionally adjusted walking features for walking duration and the jogging feature for jogging duration. Panel D accounted for death as a competing event using Fine–Gray subdistribution hazard regression and retained the covariate adjustments used in Panel C. †Variability measures in Panel C were also adjusted for their corresponding mean values.

**Supplementary Table 5. Lagged analyses of the associations between gait-related motor features and incident Parkinson's disease.**

| | **Lag period** | | | | | |
|---|---|---|---|---|---|---|
| | **3 years** | **4 years** | **5 years** | **6 years** | **7 years** | **8 years** |
| Walking: Arm swing mean amplitude | **0.57 (0.47, 0.68)***** | **0.58 (0.48, 0.71)***** | **0.53 (0.42, 0.66)***** | **0.56 (0.43, 0.73)***** | **0.58 (0.41, 0.83)**** | **0.31 (0.14, 0.68)**** |
| Walking: Arm swing amplitude variability | **1.30 (1.04, 1.63)*** | **1.36 (1.09, 1.70)**** | 0.97 (0.68, 1.39) | 0.93 (0.61, 1.41) | 0.83 (0.46, 1.49) | 0.60 (0.15, 2.46) |
| Walking: Mean cadence, min | **1.38 (1.20, 1.59)***** | **1.41 (1.21, 1.64)***** | **1.55 (1.30, 1.86)***** | **1.51 (1.23, 1.85)***** | **1.54 (1.16, 2.04)**** | 1.35 (0.79, 2.30) |
| Walking: Cadence variability | 0.84 (0.70, 1.02) | 0.85 (0.70, 1.03) | 0.79 (0.62, 1.01) | 0.78 (0.59, 1.04) | 0.88 (0.62, 1.24) | 0.60 (0.24, 1.47) |
| Jogging: Arm swing mean amplitude | **0.71 (0.56, 0.91)**** | **0.75 (0.59, 0.96)*** | 0.78 (0.60, 1.03) | **0.64 (0.44, 0.94)*** | 0.79 (0.52, 1.20) | 1.07 (0.60, 1.88) |

Models were estimated using Cox proportional hazards regression after progressively excluding participants diagnosed with Parkinson’s disease within 3, 4, 5, 6, 7, or 8 years after the baseline accelerometer assessment. All models were adjusted for age, sex, height, body mass index, diabetes mellitus, dystonia, arthrosis, depression, and walking or jogging duration, as appropriate. Models of gait variability were additionally adjusted for their corresponding mean values. Values are hazard ratios with 95% confidence intervals.

* $p < 0.05$; ** $p < 0.01$; *** $p < 0.001$.

**Supplementary Table 6. Cumulative events and percentage of incident Parkinson’s disease among evaluable subjects.**

| | **Follow up duration** | | | | | | |
|---|---|---|---|---|---|---|---|
| | **By 3rd year** | **By 4th year** | **By 5th year** | **By 6th year** | **By 7th year** | **By 8th year** | **By 9th year** |
| Events | 27 | 47 | 88 | 119 | 162 | 203 | 217 |
| Evaluable participants | 55971 | 55828 | 55615 | 55415 | 52331 | 27257 | 3620 |
| Censored before horizon | 149 | 292 | 505 | 705 | 3789 | 28863 | 52500 |
| Percentage | 0.00048 | 0.00084 | 0.00158 | 0.00215 | 0.0031 | 0.00745 | 0.05994 |

**Supplementary Table 7. The predictive performance of different models on incident Parkinson’s disease across time.**

| Model | Metric | By 3rd year | By 4th year | By 5th year | By 6th year | By 7th year |
|---|---|---|---|---|---|---|
| Demographic model | C index | 0.540 ± 0.190 | 0.620 ± 0.184 | 0.697 ± 0.112 | 0.686 ± 0.073 | 0.690 ± 0.034 |
| | IBS | 0.000 ± 0.000 | 0.001 ± 0.000 | 0.001 ± 0.000 | 0.002 ± 0.000 | 0.002 ± 0.000 |
| | Time-dependent AUPRC | 0.001 ± 0.001 | 0.002 ± 0.002 | 0.003 ± 0.001 | 0.004 ± 0.001 | 0.005 ± 0.001 |
| | Time-dependent AUROC | 0.540 ± 0.190 | 0.620 ± 0.184 | 0.698 ± 0.112 | 0.686 ± 0.073 | 0.690 ± 0.034 |
| Gait feature model | C index | 0.629 ± 0.187 | 0.668 ± 0.112 | 0.737 ± 0.095 | 0.757 ± 0.062 | 0.771 ± 0.042 |
| | IBS | 0.0003 ± 0.0003 | 0.0006 ± 0.0003 | 0.0012 ± 0.0003 | 0.0019 ± 0.0002 | 0.0024 ± 0.0001 |
| | Time-dependent AUPRC | 0.001 ± 0.001 | 0.009 ± 0.012 | 0.023 ± 0.034 | 0.028 ± 0.036 | 0.030 ± 0.028 |
| | Time-dependent AUROC | 0.629 ± 0.187 | 0.668 ± 0.112 | 0.737 ± 0.095 | 0.757 ± 0.062 | 0.771 ± 0.042 |
| Aggregated accelerometry model | C index | 0.848 ± 0.161 | 0.853 ± 0.024 | 0.850 ± 0.052 | 0.849 ± 0.040 | 0.835 ± 0.031 |
| | IBS | 0.0003 ± 0.0002 | 0.0006 ± 0.0002 | 0.0012 ± 0.0002 | 0.0018 ± 0.0001 | 0.0023 ± 0.0002 |
| | Time-dependent AUPRC | 0.009 ± 0.009 | 0.099 ± 0.108 | 0.105 ± 0.093 | 0.132 ± 0.088 | 0.160 ± 0.078 |
| | Time-dependent AUROC | 0.848 ± 0.161 | 0.853 ± 0.024 | 0.850 ± 0.052 | 0.849 ± 0.040 | 0.835 ± 0.031 |

| | | | | | | |
|---|---|---|---|---|---|---|
| Combined model[@] | C index | 0.882 ± 0.112 | 0.868 ± 0.037 | 0.857 ± 0.039 | 0.851 ± 0.025 | 0.840 ± 0.022 |
| | IBS | 0.0003 ± 0.0002 | 0.0006 ± 0.0002 | 0.0012 ± 0.0002 | 0.0018 ± 0.0001 | 0.0023 ± 0.0002 |
| | Time-dependent AUPRC | 0.007 ± 0.006 | 0.098 ± 0.097 | 0.112 ± 0.116 | 0.141 ± 0.089 | 0.169 ± 0.074 |
| | Time-dependent AUROC | 0.882 ± 0.112 | 0.868 ± 0.037 | 0.857 ± 0.039 | 0.850 ± 0.025 | 0.840 ± 0.022 |

[@] **The model included gait and aggregated accelerometry features.**

**Abbreviation:** AUROC, area under the receiver operating characteristic curve; AUPRC, Area under the precision recall curve; IBS, Integrated Brier Score.

**Supplementary Table 8. Threshold-specific predictive performance of the demographic and gait models for incident Parkinson’s disease at the 5- and 7-year prediction horizons.**

| | 5th year (top 1%) | | 5th year (top 5%) | | 5th year (top 10%) | | 7th year (top 1%) | | 7th year (top 5%) | | 7th year (top 10%) | |
|---|---|---|---|---|---|---|---|---|---|---|---|---|
| | **Demographic model** | **Gait model** | **Demographic model** | **Gait model** | **Demographic model** | **Gait model** | **Demographic model** | **Gait model** | **Demographic model** | **Gait model** | **Demographic model** | **Gait model** |
| PPV | 0.007 | 0.014 | 0.002 | 0.009 | 0.003 | 0.006 | 0.004 | 0.03 | 0.008 | 0.015 | 0.006 | 0.011 |
| NPV | 0.998 | 0.999 | 0.998 | 0.998 | 0.999 | 0.999 | 0.997 | 0.997 | 0.997 | 0.998 | 0.998 | 0.998 |
| Sensitivity | 0.046 | 0.105 | 0.068 | 0.30 | 0.18 | 0.39 | 0.012 | 0.11 | 0.14 | 0.25 | 0.21 | 0.36 |
| Specificity | 0.99 | 0.99 | 0.95 | 0.95 | 0.90 | 0.90 | 0.99 | 0.99 | 0.95 | 0.95 | 0.90 | 0.90 |
| Number needed to screen | 139.3 | 69.6 | 463.5 | 107.0 | 347.6 | 163.7 | 281.0 | 33.1 | 122.0 | 68.4 | 165.1 | 95.1 |

Number needed to screen was calculated as the reciprocal of PPV and represents the average number of individuals within the selected high-risk group who would need to be screened to identify one incident Parkinson’s disease case.

**Abbreviation:** PPV, positive predictive value; NPV, negative predictive value.

**Supplementary Table 9. Overview of demographics and clinical data from the WearGait-PD dataset.**

| | PD (N = 100) | Control (N = 85) |
|---|---|---|
| Age, year | 67.0 ± 8.3 | 74.1 ± 9.2 |
| Male, n | 65 | 38 |
| Height (in) | 68.6 ± 4.1 | 66.5 ± 5.0 |
| Weight (kg) | 78.1 ± 17.3 | 80.6 ± 16.9 |
| Assistive device (n) | 4 | 4 |
| Hoehn & Yahr | 2.15 ± 0.60 | NA |

**Abbreviation:** PD: Parkinson’s Disease.

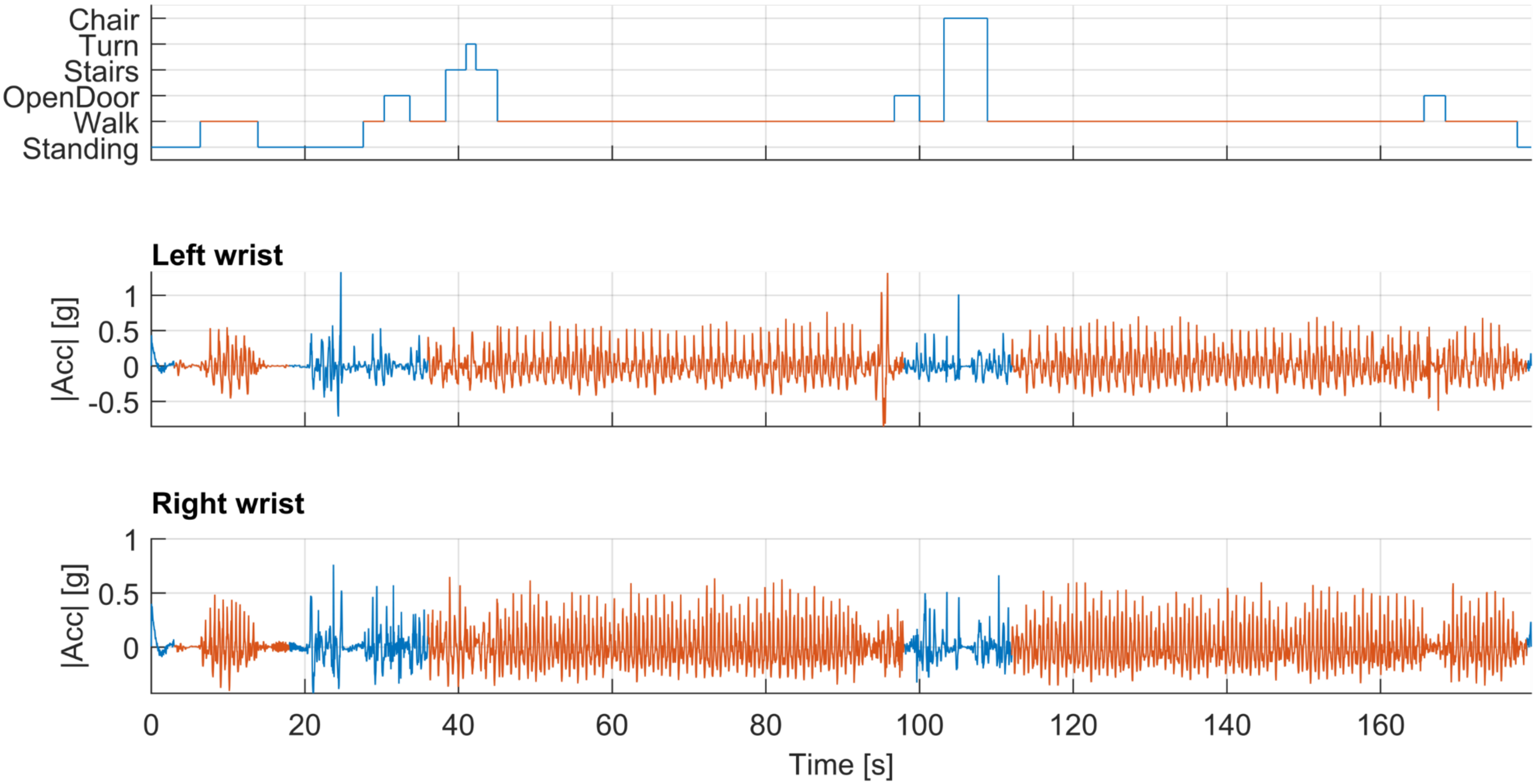

**Supplementary Figure 1.** Visualization of walking detection in the free-walking experiment of the WearGait-PD. Camera-based annotations (top) of activity behavior is visualized (walking highlighted in orange). The left and right wrist acceleration magnitude is displayed with orange indicating detected walking.

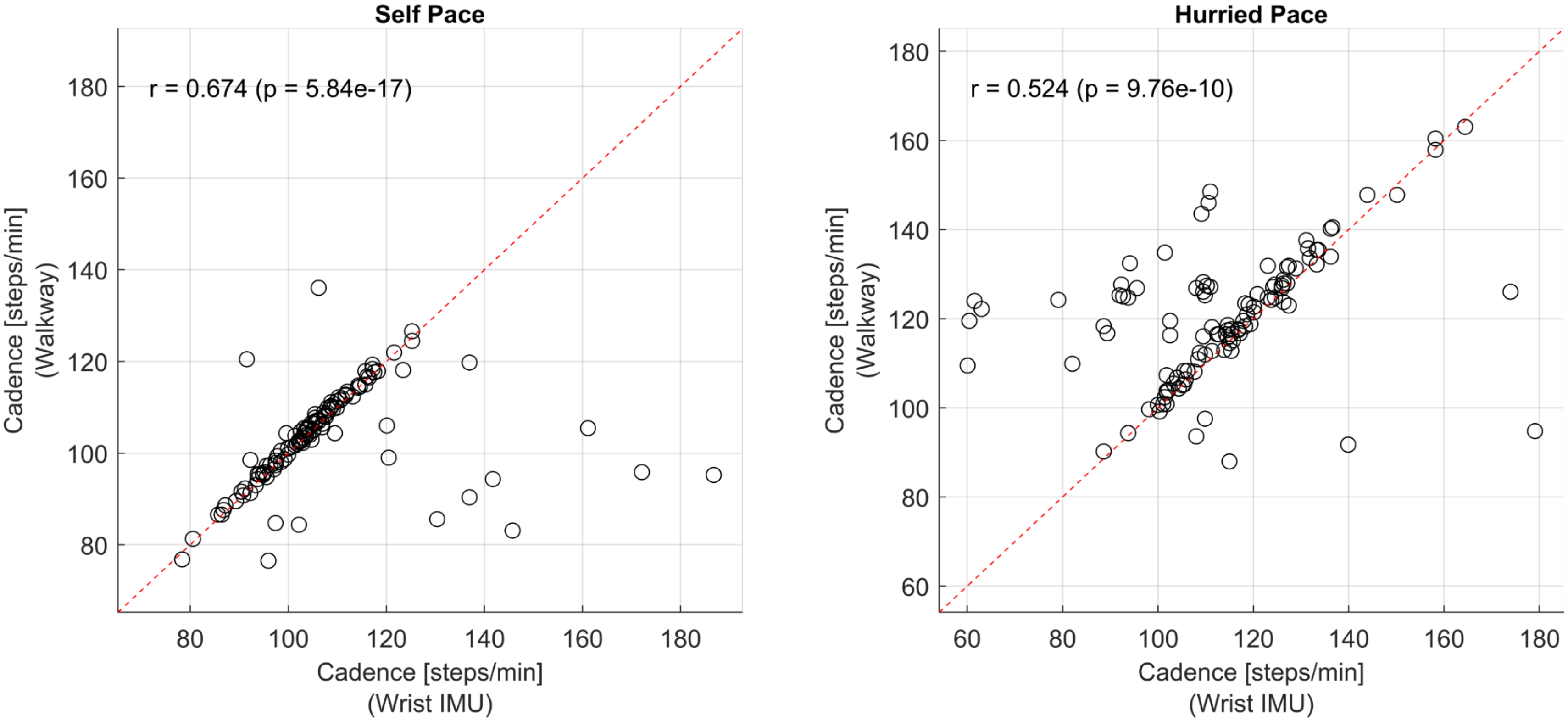

**Supplementary Figure 2.** Comparison of detected walking cadence during self-paced and hurried-pace tasks on the walkway mat. The wrist-based cadence was computed in the same period based on camera-based annotations. Correlation was assessed using Spearman’s correlation coefficient.

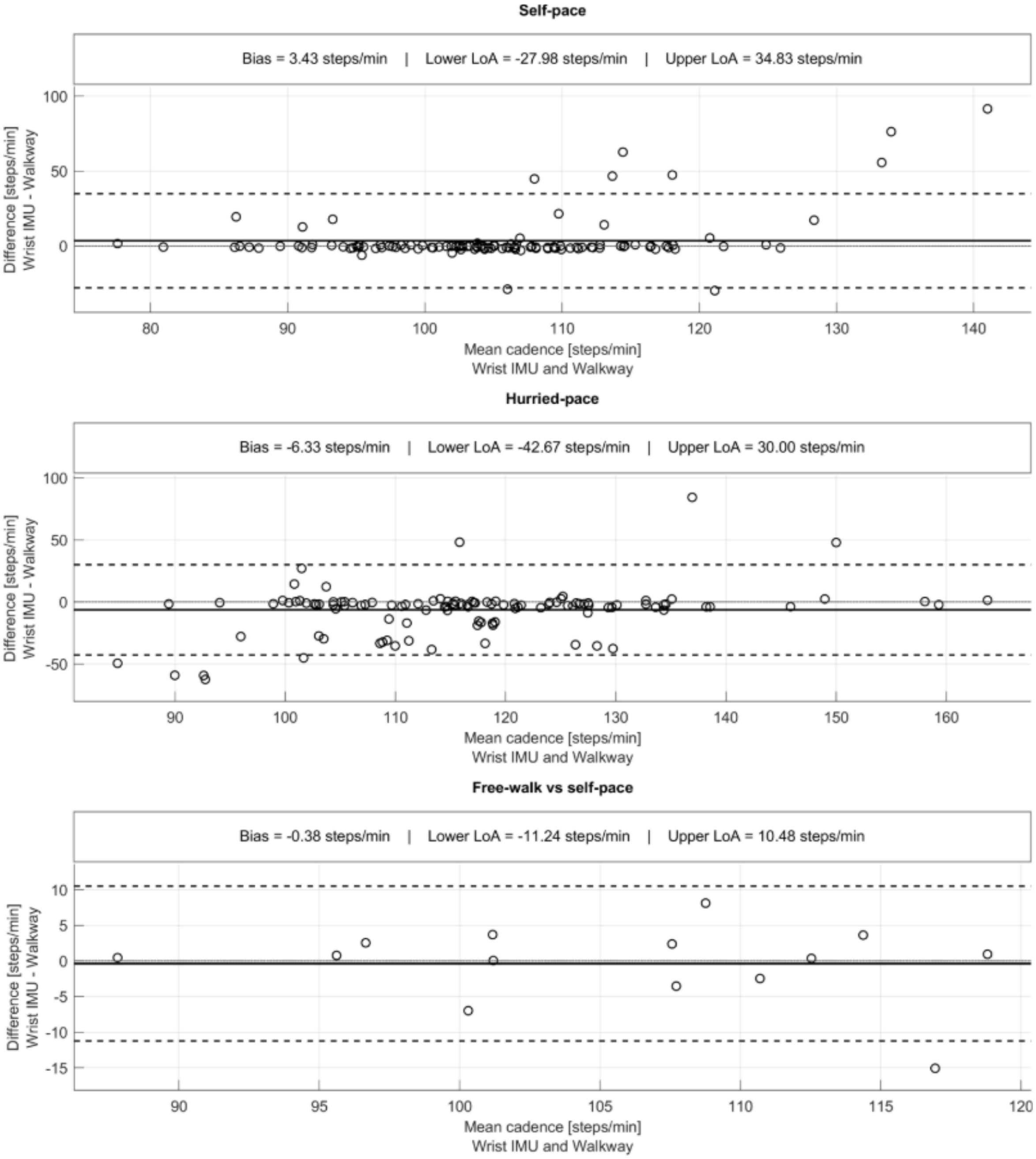

**Supplementary Figure 3.** Bland-Altman plots showing the comparison of detected walking cadence during self-pace ($n = 118$), hurried-pace ($n = 119$), as well as the self-paced task with free-walking tasks ($n = 14$). The latter comparison reflects cadence measured in different walking contexts and should therefore be interpreted as a cross-context comparison rather than strict method agreement under identical conditions. The horizontal solid line indicates the mean difference (bias; wrist IMU minus walkway), the dashed lines indicate the 95% limits of agreement, and the dotted line indicates zero difference.

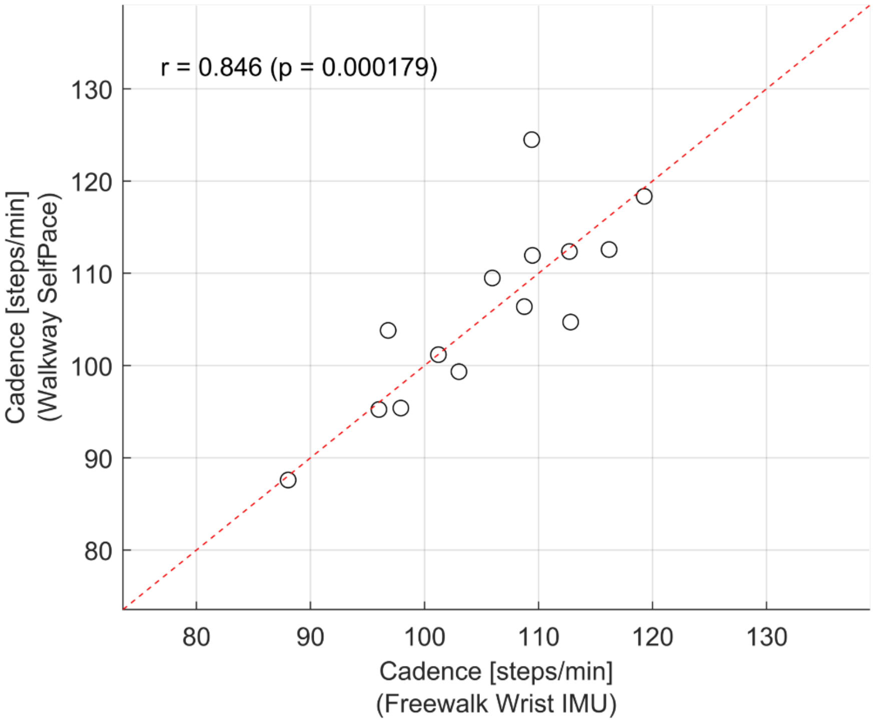

**Supplementary Figure 4.** Comparison of detected walking cadence during self-paced tasks and free-walking tasks (at different times). The wrist-based cadence was computed during detected walking period in the free-walking task. Correlation was assessed using Spearman’s correlation coefficient.

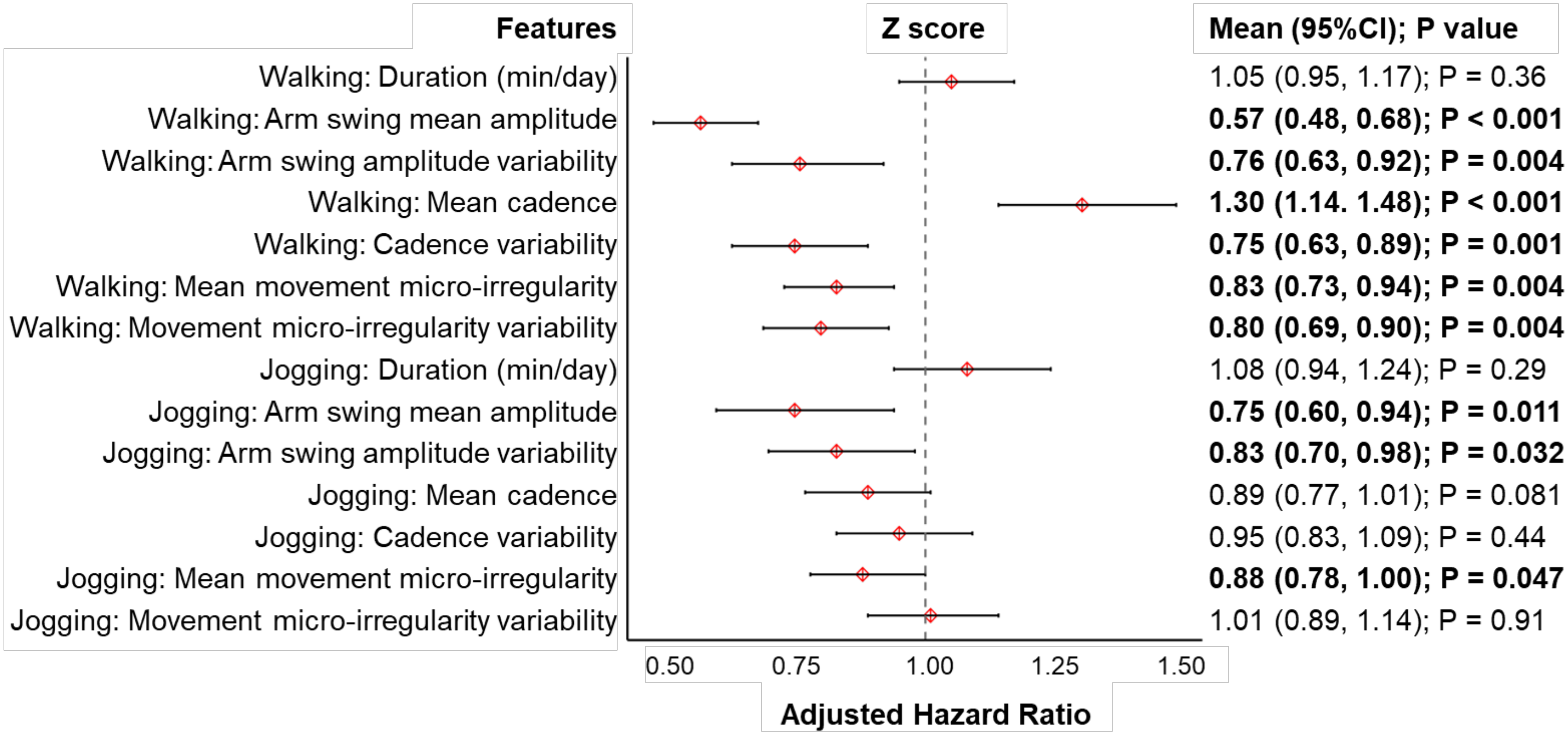

**Supplementary Figure 5.** The associations of gait-related motor features with incident Parkinson’s disease. Models were estimated with Cox regression analysis model adjusting for age, gender, height, body mass index, diabetes mellitus, dystonia, arthrosis, and depression. **Abbreviation:** CI, Confidence interval.
